# Real-world impact of Artificial Intelligence Automated Retinal Image Analysis Systems (ARIAS) on diabetic retinopathy (DR) progression and missed cases of referable DR

**DOI:** 10.64898/2026.12.16.26370617

**Authors:** Nayani G. Adhikari, Royce Shakespeare, Abraham Olvera-Barrios, Ryan Chambers, Louis Bolter, John Anderson, Laura Webster, Samantha S. Mann, Alasdair Warwick, Jiri Fajtl, Roshan Welikala, Sarah A. Barman, Catherine Egan, Adnan Tufail, Christopher G. Owen, Alicja R. Rudnicka, the ARIAS Research Group

## Abstract

**Background:** Automated retinal image analysis systems (ARIAS) are effective for detecting diabetic retinopathy (DR), but the impact of extending recall to 2-years for ARIAS test-negatives has not been assessed.

**Methods:** Eight ARIAS processed images, in shadow mode, from 114 432 individuals attending routine digital screening at the multiethnic North-East London (NEL) diabetic eye screening programme (DESP) between Jan-2021 to Dec-2024. Impact was measured as DR treatments received within 24 months that would not have occurred under 2-year recall of ARIAS test-negatives.

Progression rates to referable DR were determined for all individuals with no-referable DR at baseline (usual DESP pathway without ARIAS), and validated internally (all registered NEL encounters, 2012–2024) and externally (multiethnic South-East London DESP, 2012–2023). Progression rates were also determined for those who were also ARIAS test-negative at baseline.

**Findings:** Compared with current care without ARIAS, two-year recall of ARIAS test-negatives would have resulted in 0-10 missed or delayed DR treatments per 114 432 individuals screened, depending on the ARIAS. There was no evidence of ethnic inequity.

Progression to proliferative DR was low, even among those with mild/background DR in both eyes at baseline (0·56% [95% CI 0·43–0·73] over two years, human-only pathway). Both validation datasets confirmed these rates. Progression to referable DR was lower in the subset who were also ARIAS test-negative at baseline. For all individuals with no-referable DR at baseline, the proportion progressing to proliferative DR after 1-year following usual DESP pathway was higher/similar to the proportion progressing after 2-years in the subset with no-referable DR that were ARIAS test-negative at baseline.

**Interpretation:** Risk of missed or delayed treatment under two-year recall of ARIAS test-negative is low overall and across ethnic groups, supporting real-world use of ARIAS in diabetic eye screening to extend re-screening intervals and create capacity.

**Funding:** Wellcome Trust (2022, 224390/Z/21/Z).

**Research in context:** *Evidence before this study:* Diabetic retinopathy (DR) is a progressive microvascular complication of diabetes and a major cause of preventable visual impairment. We searched PubMed from 2019 to 2026, for studies conducted in humans using the following search terms: (“Diabetic Retinopathy”[Mesh] OR “diabetic retinopathy”[tiab]) AND (“Disease Progression”[Mesh] OR “disease progression”[tiab] OR progression[tiab] OR “progression rate”[tiab] OR (progression[tiab] AND proliferative[tiab] AND “diabetic retinopathy”[tiab])) AND (“Incidence”[Mesh] OR incidence[tiab] OR “natural history”[tiab] OR “longitudinal study”[tiab] OR “cohort study”[tiab] OR “observational study”[tiab] OR “follow-up study”[tiab]), excluding treatment, therapy, intervention, and clinical trial studies. Previous longitudinal studies have shown that DR progression is strongly associated with baseline retinopathy severity, with substantially higher risks of progression to sight-threatening or proliferative DR among people with existing non-proliferative disease than among those with no retinopathy. However, reported progression rates vary considerably between studies because of differences in study populations, baseline retinopathy severity, grading systems, follow-up duration, and definitions of progression. Contemporary evidence describing real-world progression from specific non-referable diabetic retinopathy grades over short screening intervals in large, routinely screened populations remains comparatively limited. Evidence is also limited on longitudinal analysis around the safety of automated retinal image analysis systems (ARIAS) in routine screening, particularly regarding screening recall, subsequent progression and treatment among people classified as test negative.

*Added value of this study:* We assessed the impact of ARIAS on potential missed treatment opportunities if ARIAS were to be used to triage test-positives for human grading and test-negatives for screening recall in 2-years. Using real-world data from diverse population of 114 432 individuals undergoing routine digital screening for DR, images were processed, in shadow mode, through eight ARIAS algorithms. Individuals were followed-up for 24 months after baseline to ascertain DR treatments received after baseline that would not have occurred under 2-year recall of ARIAS test-negatives. Progression rates to referable DR were determined for all individuals with no-referable DR at baseline (final agreed human grade) and validated against two large multiethnic screening centres of all individuals registered since 2012. Compared with current screening care pathways without ARIAS, two-year recall of ARIAS test-negatives would have resulted in 0-10 missed or delayed DR treatments per 114 432 individuals screened, depending on the ARIAS, over the subsequent 24 months (≤0·009%). There was no evidence of ethnic inequity. Compared with usual DESP care pathways those also classified as ARIAS test-negative had lower progression rates to referable DR over the next 1 and 2 years. For all individuals with no-referable DR at baseline, the proportion progressing to proliferative DR after 1-year following usual DESP care pathways was higher/similar to the proportion progressing for proliferative DR after 2-years in those with no-referable DR that were also ARIAS test-negative at baseline.

*Implications of all the available evidence:* Our findings suggest that ARIAS can identify those at low short-term risk of presence or development of referable DR requiring treatment, while substantially reducing the volume of screening encounters needing human grading. Although a proportion of referable disease would have been missed, this resulted in an even smaller proportion of missed/delayed treatment opportunities (≤0.009%) over a 2-year follow-up period. The low 2-year progression rates to referable DR observed among ARIAS test-negative patients, whose human final grade was mild DR at baseline suggest that extending recall to 2 years for ARIAS test negative encounters is safe. This could further reduce screening appointments beyond reductions already achieved through existing biennial screening pathways. These findings support the use of ARIAS not only as a triage tool but also for extended screening intervals from 1 to 2 years. Nevertheless, on-going surveillance after implementation will be important.

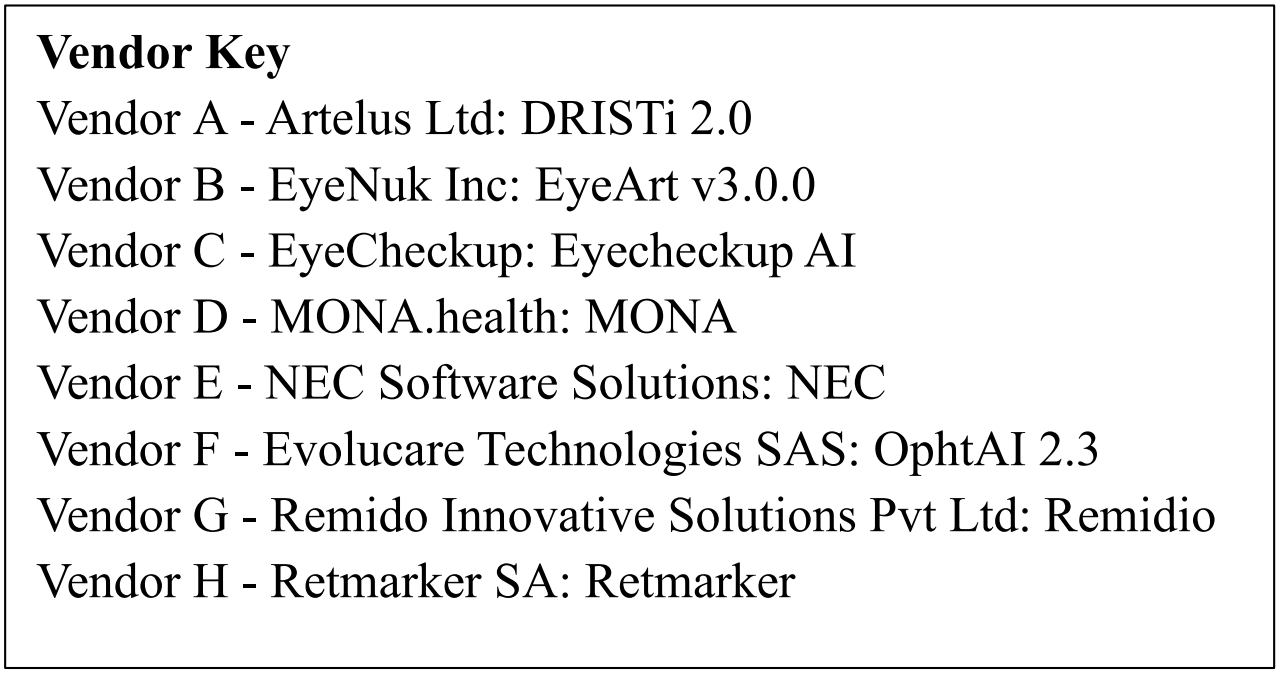

## Introduction

Diabetes has become one of the most significant public health challenges worldwide, with its prevalence continuing to rise rapidly. It is a major contributor to long-term complications, disability, and premature mortality. The International Diabetes Federation (IDF) Diabetes Atlas (11^th^ edition) estimates that 589 million adults^1^ (11·1%; around one in nine) were living with diabetes globally in 2024, and this number is expected to increase to 853 million by 2050.^2^

Among the many complications of diabetes, diabetic retinopathy (DR) is a principal cause of new cases of visual impairment and blindness in working-age adults.^3,4^ However, vision loss is largely preventable when sight-threatening stages are detected early and treated according to established clinical thresholds.^5^ Beyond its clinical impact, DR also imposes a substantial economic burden.^6^ DR progression varies according to sociodemographic and regional factors. Studies conducted after 2000 in South Asia, Sub-Saharan Africa, the Caribbean, and South-East Asia report that annual progression from mild DR to proliferative diabetic retinopathy (PDR) ranges from 0·0% to 1·5%.^7^

Early detection of diabetic eye disease through screening is a critical and cost-effective strategy in diabetes care.^5,8,9^ In England, the NHS Diabetic Eye Screening Programme (DESP) offers annual screening for all people with diabetes aged ≥12 years, with biennial screening since October 2023 for those with two consecutive annual screens without DR.^10,11^ English National standards set an achievable uptake at ≥85%,^12^ making DESP an important healthcare contact early in the diabetes life course.

Automated retinal image analysis systems (ARIAS) have the potential to triage patients within DESP for human grading to facilitate 2-year recall pathways for those at low risk of presence or progression. An ARIAS test-positive result indicates either the presence of some level of DR, a non-assessable image, or an algorithmic technical failure requiring human review. An ARIAS test-negative result indicates no DR detected. Reported sensitivities across eight ARIAS platforms range from 83·7% to 98·7% for DR which the usual human grading pathway had found to be at a level requiring referral (‘referable DR’) to Hospital Eye Service (HES). The ARIAS sensitivities were 96·7% to 99·8% for images sets with a human grade of moderate-to-severe non-proliferative DR and 95·8% to 99·5% for PDR.^13^ However, evaluating the risk of missed treatment opportunities among ARIAS-negative cases at baseline (earliest encounter available) and over a 2-year screening interval is essential before any implementation of ARIAS into current screening pathways. This paper aims to evaluate the risk of missed or delayed treatment opportunities among individuals attending for routine digital screening (RDS) who had ARIAS test-negative outcomes.^13^ It assesses the safety of extending the recall interval to 24 months after an ARIAS test-negative outcome, thereby providing evidence relevant to a potential reduction in the human grading workload. This study also provides contemporary rates of progression^7^ from no-referable to referable DR by relevant population subgroups. Rates were validated against two large multiethnic screening centres of all individuals attending for RDS since 2012.

## Methods

### Study design, data sources, and participants

This study used data from the NEL-DESP, which is delivered by Homerton Healthcare NHS Foundation Trust.^13,14^ The programme covers seven inner-city boroughs in North-East London, an area characterised by substantial ethnic diversity, socioeconomic deprivation, and high mortality rates.^15^ Screening is delivered according to UK National Screening Committee (UKNSC) standards.^16–19^ Eligible individuals aged 12 years or older are identified through the general practice database of newly diagnosed diabetes patients being referred to local DESP for diabetic eye disease screening within three months of diagnosis notification. Individuals who miss or cancel appointments are offered further opportunities to attend within the same year.^20,21^

At screening, specialist staff recorded clinical history and visual acuity and acquired two 45° retinal photographs per eye after pharmacological dilation, centred on the fovea and optic disc. Images were assessed by up to three trained human graders, following UKNSC guidance, to determine the presence and severity of DR^17,18^ and to provide grading quality assurance.^19^

The UKNSC grading classifications and commensurate Early Treatment Diabetic Retinopathy Study (ETDRS) retinopathy grade scores are as follows.^22^

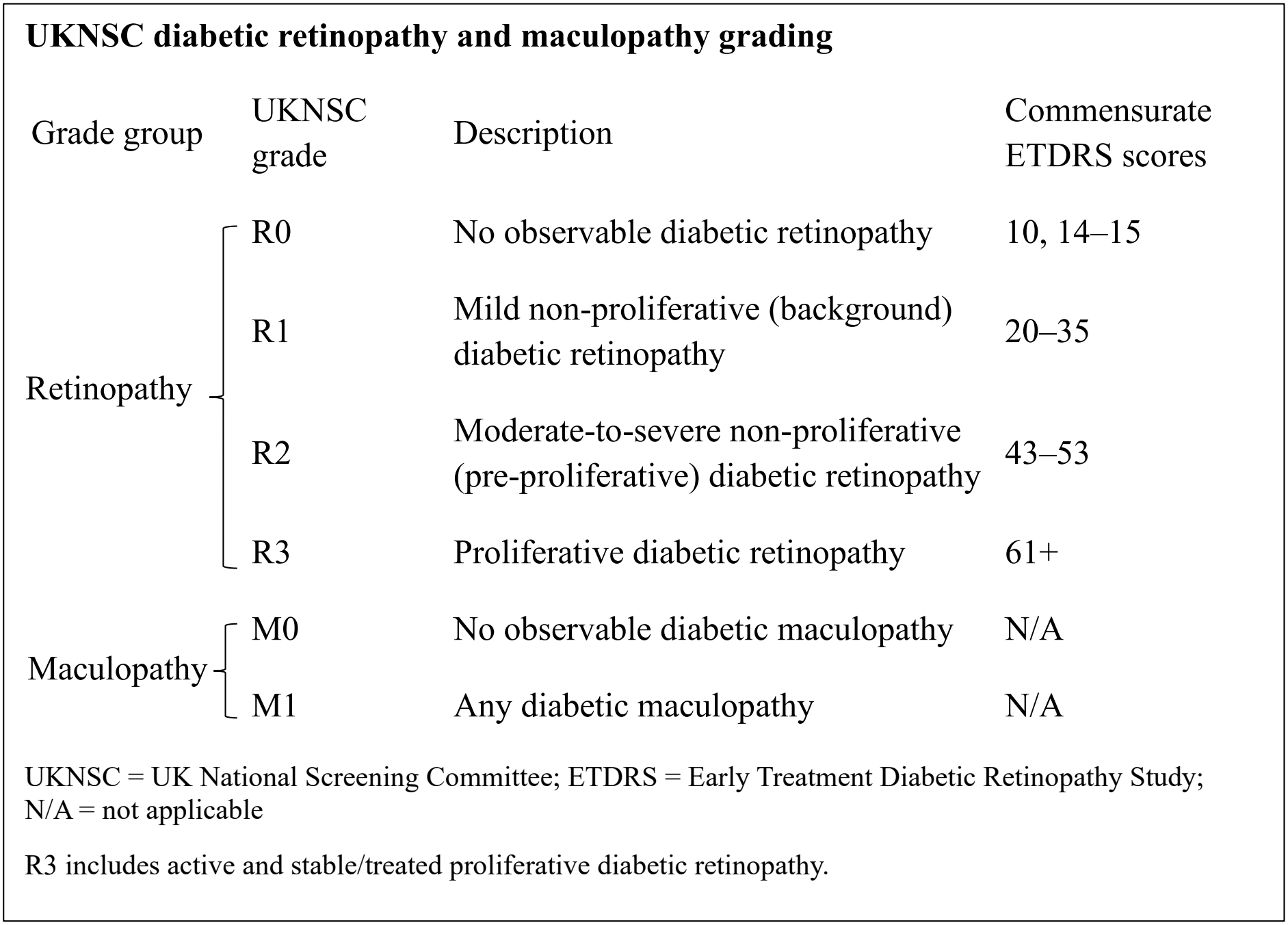

Within the English NHS DESP, R0M0 and R1M0 are considered no-referable DR, whereas M1, R2, and R3 are classified as referable DR. Potentially sight-threatening cases are referred to HES for review/treatment. Screening encounters with referable disease or ungradable images are assessed by a referral outcome grader, who confirms whether referral to HES is required for specialist assessment and treatment. Individuals with no-referable DR are invited for repeat screening according to programme protocol.^17^

The following three datasets were used in the present study.

**Dataset 1:** A subset of patients from our previous ARIAS evaluation^13^ who attended for RDS at baseline (excluding those who were pregnant) were included and followed up to December 2024 (N=114 432; Figure S1). All patients followed usual DESP pathways (without ARIAS) and their encounters were also assessed in shadow by eight ARIAS.^13^

**Dataset 2:** Internal validation dataset^14^ included patients registered with NEL-DESP from January 2012, attending RDS at baseline (excluding those who were pregnant), and were followed up to December 2024. This dataset was used solely to assess whether DR progression rates observed in Dataset 1 (usual DESP pathway without ARIAS) were consistent with those observed over a longer period in the same screening population (N=213 123; Figure S2).

**Dataset 3:** External validation dataset included a similarly ethnically diverse DESP of patients registered with South-East London (SEL-DESP) from January 2012, attending for RDS at baseline (excluding those who were pregnant), and were followed up to September 2023. This dataset was used solely to assess whether DR progression rates were consistent with those observed in Dataset 1 and Dataset 2 (N=90 963; Figure S3).

Routinely collected DESP data included age, sex, self-reported ethnicity (classified according to Office for National Statistics categories: White, Black, South Asian, Chinese, any other Asian, mixed, other, and unknown),^23^ type of diabetes (type 1, type 2, other, or unknown), self-reported duration of diabetes, DR grade in the worse eye (increasing severity defined as R0M0, R1M0, R2M0, R1M1, R2M1, R3M0, R3M1),^18^ and index of multiple deprivation (IMD) quintiles, where quintile 1 represents the most deprived and quintile 5 the least deprived areas.^24^ Date of death and date of moving out of area are routinely checked before sending appointment invitations.

### Statistical Analysis

For analysis, ethnic categories were collapsed into seven groups: White, Black, South Asian, other Asian, mixed, other and unknown. Age was classified into five groups: <45, 45–54, 55– 64, 65–74, and 75+ years.

DR progression was defined as the transition from no-referable DR (R0M0 or R1M0) at baseline to referable DR (R1M1, R2, or R3) within 1 year (0–15 months, allowing an additional three months for appointment slippage) and cumulatively within 2 years (0–27 months, including the same 3-month allowance). Counts and progression rates were calculated as the proportion of those with no-referable DR at baseline that progressed, with binomial exact 95% confidence intervals (CIs). Dataset 1 was used to determine progression rates under the usual DESP pathway (without ARIAS) and for the subset with ARIAS test-negative outcomes at baseline (indicative of absence of DR).

Progression rates (usual DESP pathway without ARIAS) were validated internally (all registered NEL encounters, 2012–2024) and externally (multiethnic SEL-DESP, 2012–2023). Rates were also determined by population subgroups age, sex and ethnicity.

We assessed the impact of ARIAS on potential missed treatment opportunities if ARIAS were to be used to triage test-positives for human grading and test-negatives for screening recall in 2-years.

Individuals were followed-up for 24 months after baseline to ascertain DR treatments received after baseline that would not have occurred under 2-year recall of ARIAS test-negatives.

Using linked electronic health records for those referred to HES under usual DESP pathways (without ARIAS), either at the baseline visit or at a future encounter within 24 months of baseline, we identified treatment received within 1 year and between 1 and 2 years of referral date (Figure 1). This linkage to treatments received under usual care was restricted to those that were also ARIAS test-negative at baseline, to capture ‘missed or delayed treatment opportunities’ if ARIAS test-negatives were to be recalled for re-screening in 2 years. Treatments for both DR and non-DR conditions were counted.

**Figure 1:**
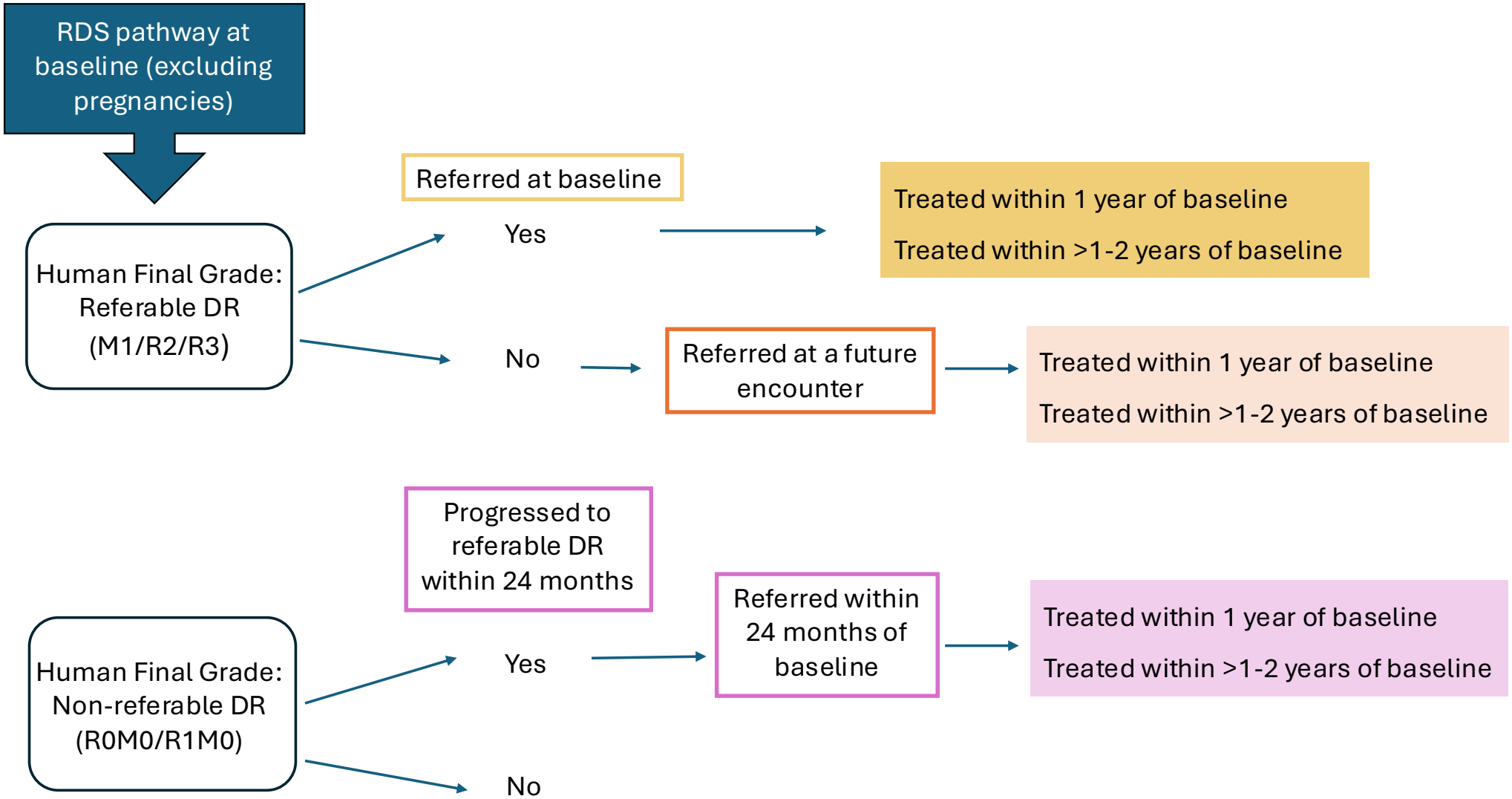
Usual diabetic eye screening programme pathways (without ARIAS) illustrating referral patterns to Hospital Eye Services for which treatments received were subsequently obtained using electronic health record linkage specifically for all that were also ARIAS test-negative at baseline. RDS - Routine Digital Screening.

In addition, ETDRS scores were mapped to the UKNSC feature-based grading for encounters graded R1M0 at baseline (usual DESP pathway without ARIAS) in Dataset 1 (Supplementary material, pp. 6–7). This is an approximation because ETDRS scores are based on seven fields whereas two fields are captured per eye in DESP. Table S1 shows the mapping process for R1, where score 35 was further subdivided into a 35-low and 35-high; the latter was assigned when cotton wool spots were present or when two or more of the following features were present: haemorrhage, exudate or venous loops. Level 35-low was assigned when only one of these features was present.

## Results

In Dataset 1, a total of 114 432 patients with a baseline encounter that occurred in the RDS pathway, excluding those screened during pregnancy at baseline, were included (Figure S1). At baseline, mean (SD) age was 59·5 (14·2) years and 53·4% were male. Most participants were South Asian (39·3%) or White (32·2%), followed by Black (15·7%), other Asian (6·9%), and other/mixed/unknown (5·9%) groups. Around 36·4% lived in the most deprived group (IMD quintile 1). At baseline, 71·5% had no DR (R0M0), 20·1% had background DR without maculopathy (R1M0), and only 5·4% had more severe grades. The median (IQR) duration of diabetes at baseline was 6·9 (3·0–13·1) years (Table S2). ARIAS test performance characteristics for the RDS pathway agree with our published results^13^ (Table S3). Depending on vendor, 30–84% of routine screening encounters were ARIAS test-negative and would not need human grading.

Table S4 presents baseline demographic and clinical characteristics for Dataset 2 and Dataset 3.

In Dataset 1, 90.2% patients had at least one follow-up recorded up to December 2024 (Figure S1). Among individuals with no-referable DR at baseline, the median (IQR) total follow-up duration from baseline was 2·5 (2·1–3·1) years for those with R0M0 at baseline and 2·5 (2·2– 3·1) years for those with R1M0 at baseline.

### Rates of progression from no-referable DR to referable DR

Table 1 reports the proportion progressing from no-referable DR to referable DR (and each grade of referable DR) within 1 or 2 years, among patients with a final human grade of R0M0 or R1M0 at baseline in one or both eyes in Dataset 1. Patients with no DR in either eye at baseline had the lowest risk of progression, whereas those with R1M0 in both eyes had the highest risk. The 1-year incidence of referable DR was 0·5%, 3·2%, and 11·3% among patients with no DR in either eye, R1M0 in one eye, and R1M0 in both eyes, respectively; corresponding 2-year cumulative rates were 1·2%, 6·4%, and 20·8%. Most incident referable DR cases were R1M1, while progression to R2M0/M1 and R3M0/M1 was substantially lower.

Progression to PDR remained rare even among patients with R1M0 in both eyes at baseline, 0·24% within 1 year and 0·56% within 2 years, approximately double the 1-year rate.

**Table 1:**
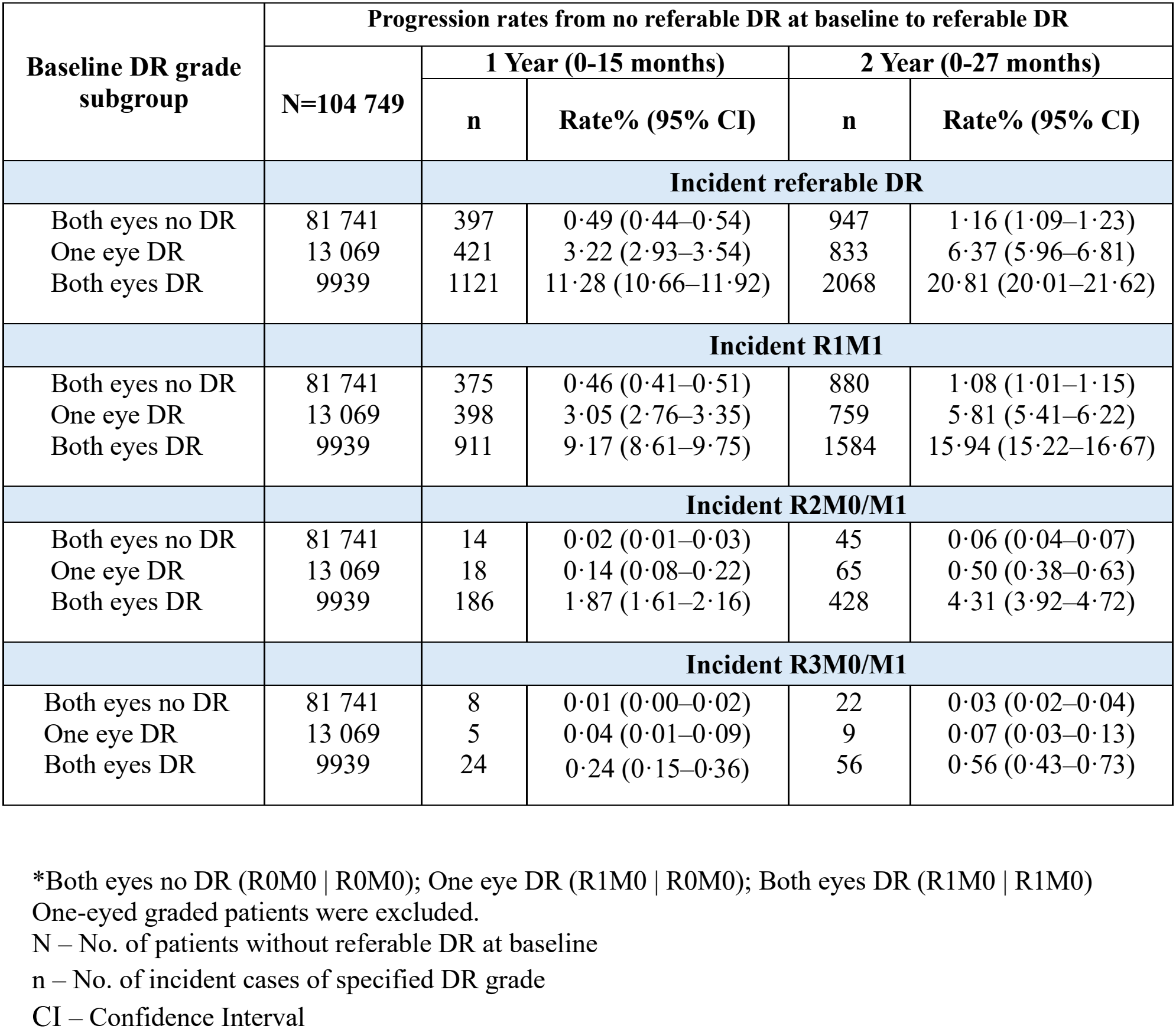
Dataset 1 - proportion (%) developing referable diabetic retinopathy (DR) within specified time intervals from baseline, among patients graded by humans as no DR (R0M0) or background/mild DR without maculopathy (R1M0) at baseline in one or both eyes*.

Progression rates observed in the internal and external validation DESP datasets (Dataset 2 and Dataset 3) were largely consistent with these findings (Table S5).

Table S6 presents progression rates for Dataset 1 in the usual DESP pathway (without ARIAS) by socio-demographic factors, including age, sex, and ethnicity (for the three major ethnic groups). Progression rates were similar across age groups, with overlapping CIs for all subgroups (R1M1, R2, and R3), indicating no clear differences in 1-year progression by age.

However, younger age groups showed slightly higher progression rates at 2 years compared with older adults. There was no significant difference in progression rates between males and females. Black individuals showed the highest progression rates, followed by South Asians, and then White individuals.

Progression patterns by ethnicity in Dataset 1 were generally consistent with Dataset 2. However, in Dataset 3, progression rates were highest in South Asians, followed by Black and then White individuals. Older adults had lower progression rates compared with younger adults, and males showed slightly higher progression rates than females in both Dataset 2 and Dataset 3 (Table S7).

Table S8 presents progression rates among the subset of patients with R0M0 or R1M0 at baseline in one or both eyes (Dataset 1 - usual DESP pathway without ARIAS) who were also ARIAS test-negative for vendor algorithms A–H.

Compared with the usual DESP pathway, progression rates from R0M0 or R1M0 at baseline among the subset that were also ARIAS test-negative were lower across all eight vendors at both 1 and 2 years (Figures 2A and 2B). Broadly, 2-year progression rates from no-referable DR to referable DR among those with ARIAS test-negative outcomes were either lower or comparable to the 1-year progression rates under the usual DESP pathway (Table S8 - Dataset 1).

Among patients with R1 present in both eyes at baseline, the 2-year progression rates to R3 among ARIAS test-negatives were lower than the 1-year progression rates observed in the usual DESP pathway. Similarly, 2-year progression rates to R2 were lower in seven of eight ARIAS systems and comparable in one system when compared with the 1-year rates in the usual DESP pathway (Table S8).

Among patients with R1 present in one eye at baseline, the 2-year ARIAS progression rates to R2 or R3 were generally lower than or comparable to the annual progression rates observed in the usual DESP pathway across most ARIAS (Table S8).

**Figure 2:**
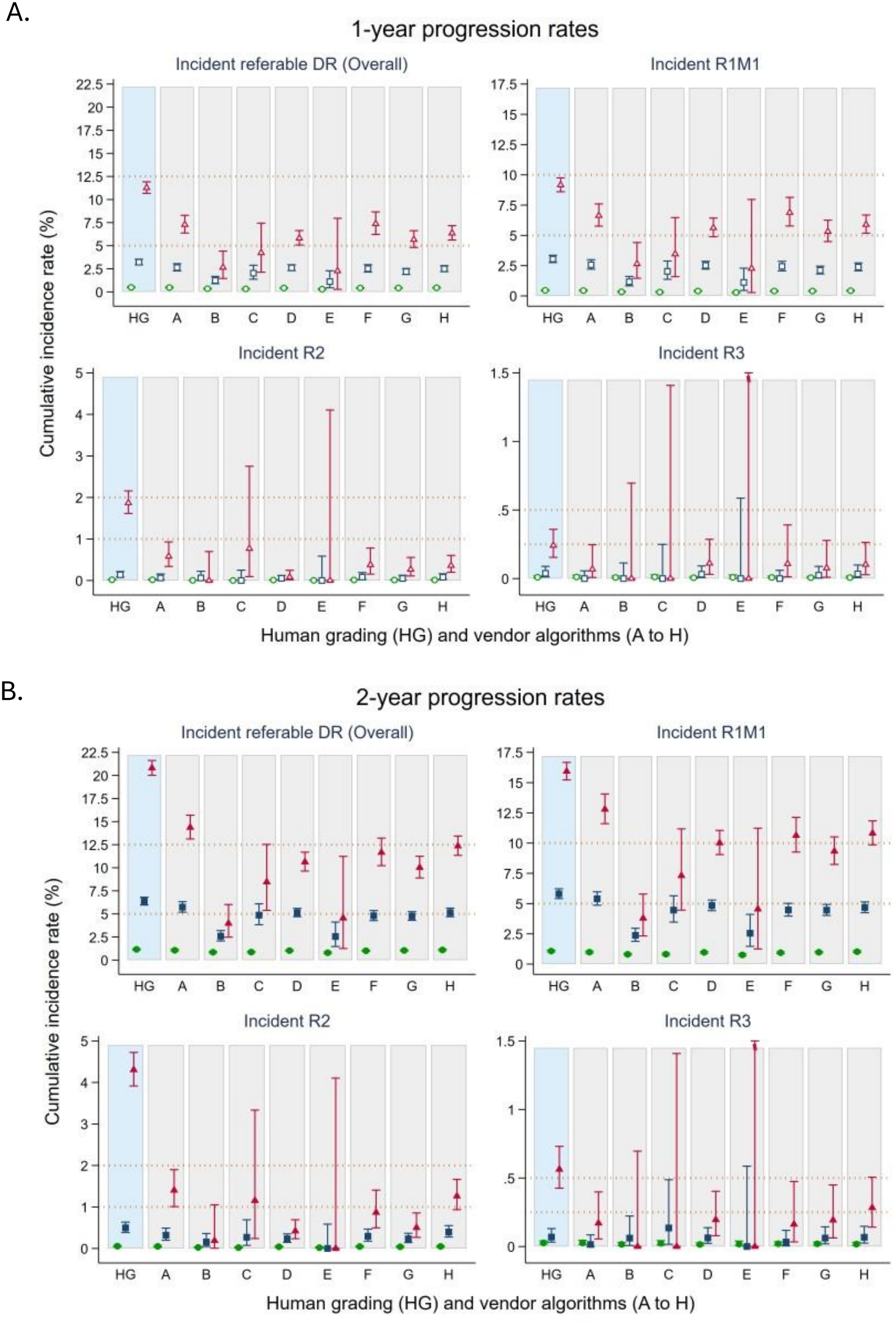
Dataset 1 - incident rates (open symbols) for referable diabetic retinopathy (DR) for human grading following usual DESP pathway (HG) and encounters with ARIAS test-negative outcomes at baseline for algorithms A to H. Panel A - One-year incident rates illustrated by open symbols Panel B - Two-year incident rates illustrated by solid symbols Error bars are 95% confidence intervals. Circular symbols represent no DR in both eyes (R0M0 | R0M0) at baseline. Square symbols represent DR in one eye (R1M0 | R0M0) at baseline. Triangular symbols represent DR in both eyes (R1M0 | R1M0) at baseline. Baseline DR grades were based on the grade in the worse eye at the end of the human grading pathway (usual DESP pathway). Numerical values are presented in Table 1 and Table S8. For display purposes, in Panel B the upper 95% confidence interval for vendor E - incident proliferative DR (R3) was truncated and marked with a break symbol. Vendor key: A = DRISTi, B = EyeArt, C = Eyecheckup, D = MONA, E = NEC, F = OphtAI, G = Remidio, and H = Retmarker.

### UKNSC feature-based grading and ETDRS scores

For those with human grades R1M0 at baseline approximately 45% mapped to ETDRS score 20, and 39% to the lower end of 35 and 16% to the higher end of 35 (Figure 3; Table S9). Compared with the human grades from usual DESP pathway, ARIAS test-negative R1M0 encounters exhibit a distributional shift in ETDRS scores with a higher proportion having ETDRS scores of 20 (56·9%–66·9%), and a lower proportion with ETDRS scores 35-low (23·9% –35·1%) and 35-high (4·8% –9·2%) across all vendors (Figure 3; Table S10).

**Figure 3:**
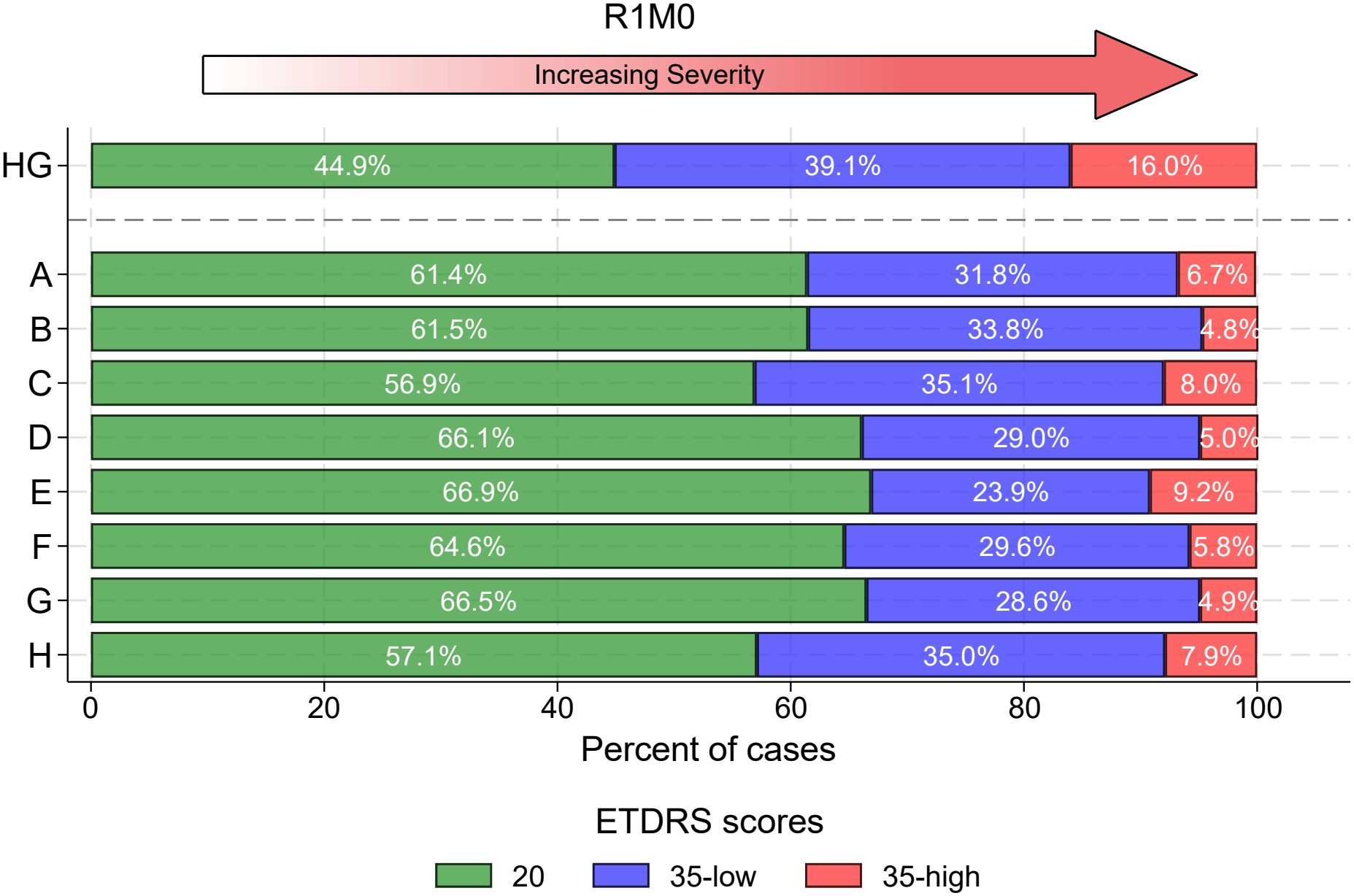
ETDRS severity distribution among R1M0 encounters for human grading in usual DESP pathway and subset of these with ARIAS test-negatives outcomes for vendors A to H. Vendor key: A = DRISTi, B = EyeArt, C = Eyecheckup, D = MONA, E = NEC, F = OphtAI, G = Remidio, and H = Retmarker. HG = Final human grade at the end of usual diabetic eye screening programme pathway.

### Impact of ARIAS test-negatives and 24-month recall

HES treatments received following usual DESP pathway referrals to HES (as per Figure 1), that would not have occurred if ARIAS test-negatives were to be recalled for 2-year re-screening are summarised in Table 2 for all vendors.

ARIAS classified 0·6%–13·5% of patients with referable DR at baseline as test-negative, mostly R1M1 (>85%) (Table S11). Most missed treatment opportunities were for non-DR conditions. When focusing on DR treatments, the number of cases missed by ARIAS ranged from 0 (vendors B and E) to ten (vendor F), among 114 432 RDS episodes (Table 2). This corresponded to 0%–0·009% of people screened and followed up for 24 months, indicating a very low rate of potentially missed DR treatment opportunities in a real-world DESP. There was no clear evidence of ethnic inequity.

**Table 2:** Numerical values are the number of people that were referred to Hospital Eye Services under usual DESP pathway and subsequently treated either for DR or non-DR within 24 months of baseline encounter, for the subset that were also ARIAS test-negative at baseline. These treatments would not have occurred if ARIAS test-negatives were recalled for screening in 2-years.

| Vendor |  | Routine Digital Screening N=114 432 |  |  |  |  |  |  |
|  |  | Referable DR at baseline: referred immediately |  | Referable DR at baseline: referred at follow-up encounter |  | Referable DR developed after baseline: referred at follow-up encounter |  | Total DR treatments within 24 months of baseline† |
|  |  | **DR** | **Non-DR\*** | **DR** | **Non-DR\*** | **DR** | **Non-DR\*** |  |
|---|---|---|---|---|---|---|---|---|
| A | DRISTi | 3 | 2 | 0 | 7 | 1 | 12 | 4 |
| B | EyeArt | 0 | 0 | 0 | 0 | 0 | 9 | 0 |
| C | Eyecheckup | 4 | 5 | 1 | 1 | 0 | 10 | 5 |
| D | MONA | 5 | 4 | 0 | 8 | 2 | 21 | 7 |
| E | NEC | 0 | 0 | 0 | 0 | 0 | 5 | 0 |
| F | OphtAI | 8 | 3 | 1 | 4 | 1 | 18 | 10 |
| G | Remidio | 3 | 5 | 0 | 5 | 1 | 20 | 4 |
| H | Retmarker | 5 | 2 | 0 | 4 | 2 | 20 | 7 |

\*Non-DR treatments included treatments such as anti-VEGF/Eylea injections, phacoemulsification, YAG capsulotomy, blepharoplasty, and treatments for branch/central retinal vein occlusion and ptosis.
†This includes proliferative disease or maculopathy.

Tables S11–S13 provide a more granular breakdown of Table 2 by referable DR grade and treatment period.

## Discussion

Progression from no-referable to referable DR were highest among patients with mild or background DR in both eyes (rather than one eye), with higher proportion progressing to R1M1 rather than R2 or R3. Similar progression patterns were observed in the validation datasets, supporting the robustness of the main findings.

Progression to referable DR was lower in the subset who were also ARIAS test-negative at baseline. For all individuals with no-referable DR at baseline, the proportion progressing to proliferative DR after 1-year following usual DESP pathway was higher/similar to the proportion progressing after 2-years in the subset with no-referable DR that were ARIAS test-negative at baseline.

Compared to usual DESP pathway without ARIAS, progression rates from no-referable DR at baseline to referable DR at 1 year or 2 years were lower for ARIAS test-negatives for the same time intervals for all referable DR subgrades. For patients with R1 in both eyes at baseline, the 2-year progression rate to R3 was lower in the subset that was ARIAS test-negative than the 1-year rates observed in the usual DESP pathway; progression to R2 was lower than with usual DESP pathway in seven of eight ARIAS and comparable in one. Similarly, among patients with R1 in one eye at baseline, 2-year ARIAS progression rates to R2 or R3 were generally lower than or comparable to the annual progression rates in the usual DESP pathway.

Potential missed DR treatment opportunities among ARIAS test-negative that had or developed referable DR (as per human grading in usual DESP pathway) were very low, ranging from 0 to ten cases per 114 432 people screened in the RDS pathway and followed up for 24 months. This indicates low treatment rates following HES referral DR cases that were ARIAS test negative. There was no evidence of ethnic inequity, but the low number of missed or delayed DR treatments limited statistical power to detect ethnic differences over 2 years.

The approximate ETDRS mapping showed that ARIAS test-negative R1M0 encounters predominantly mapped to ETDRS level 20 or 35-low across vendors, while only 5–9% mapped to ETDRS 35-high, suggesting that relatively few test-negative encounters were at the more severe end of the R1M0 severity spectrum.

Our findings are consistent with previous literature reporting that progression to PDR is higher among individuals with mild DR compared with those with no DR at baseline.^7,25^ In addition, several previous studies have reported a decreasing incidence of DR with increasing age,^7,14,26^ while no significant differences were observed by sex.^7,27^ Similarly, our results showed that DR progression was higher among younger adults compared with older adults, and CIs for males and females often overlapped, suggesting no clear sex-based differences in progression. Ethnicity-specific analyses were not reported in most previous studies, whereas our study provides progression rates stratified by ethnicity.^25^

There is a need for DR progression studies conducted in developed countries with high-quality healthcare systems that report results stratified by age, sex, and ethnicity.^7^ Previous studies have often been based on relatively small sample sizes,^28^ and many have focused primarily on patients with type 2 diabetes.^27,29,30^ Studies that also include individuals with type 1 diabetes are therefore important to better understand DR progression across the wider diabetic population.

Our study addresses these gaps by analysing a large, ethnically diverse clinical population including individuals with both type 1 and type 2 diabetes. We report DR progression rates by DR grade in each eye, stratified by age, sex, and ethnicity, providing a more detailed understanding of progression patterns across demographic groups. Furthermore, consistency of the findings was assessed using the NEL-DESP internal validation dataset (Dataset 2) and the SEL-DESP external validation dataset (Dataset 3); both populations were ethnically diverse.

Most previous studies examining DR progression are not recent, with several conducted before 2000 and only a few after 2000.^7^ Since then, DR screening programmes, clinical management, and population characteristics have evolved, making it important to reassess progression patterns in contemporary screening settings. This study therefore provides updated evidence reflecting current DR screening practice.

In addition, many earlier studies assessed any DR progression, whereas our analysis focused specifically on progression from a no-referable to a referable DR state, which is more relevant for screening programmes and clinical referral pathways. Previous studies have also generally considered progression to sight-threatening DR or PDR as composite outcomes,^7,25^ rather than examining progression according to baseline DR grade in each eye or distinguishing progression to specific referable DR grades. Furthermore, we examined how R1 grading in the UKNSC grading system corresponds to the ETDRS classification, to facilitate comparison with previous studies based on the ETDRS system.

Limitations of this study include the difficulty in directly comparing our findings with previous literature, as different studies have examined varying DR progression states and used different definitions of DR progression. Some studies report higher progression rates than those observed in our analysis; however, these differences may largely reflect variations in study design, progression definitions, and characteristics of the study populations.

In conclusion, our study showed that, when graded by humans (usual DESP pathway), real-world progression from no-referable to referable DR over 1 or 2 years was low, with progression to PDR remaining rare even among patients with R1M0 in both eyes at baseline (0·56% [95% CI 0·43–0·73] at two years). Progression rates to referable DR were generally lower among ARIAS-negative outcomes than under the usual DESP pathway (and for all referable DR subgrades) at both time intervals (Table S8). In addition, missed DR treatment opportunities within 2 years following ARIAS-negative outcomes were very rare, ranging from 0% to 0·009% per screened population across ARIAS vendors. These findings suggest that ARIAS could safely support the triage for human grading within DESPs, and ARIAS test-negatives could be on two-year recall pathways where the risk of progression to sight-threatening disease is very low. Restricting 2-year recall to further subgroups of ARIAS test-negatives, such as those with no DR at the previous screen, would be expected to carry an even lower risk of progression to referable or proliferative DR.

## Data Availability

In compliance with our Data Protection Impact Assessment, raw individual patient data cannot be shared, and all data are stored by the data controller, the Homerton Healthcare NHS Foundation Trust. A fully anonymised dataset is available from the authors upon reasonable request.

## Ethical approval

The study was approved by NHS Health Research Authority and Health and Care Research Wales (Integrated Research Application System number 265637).

## Funding Statement

This work is funded by The Wellcome Collaborative Award (2022, 224390/Z/21/Z) and NHS Transformation Directorate, The Health Foundation, NHS AI Lab and managed by the National Institute for Health and Care Research (AI_HI200008). “*Ethnic differences in performance and perceptions of Artificial Intelligence retinal image analysis systems for the detection of diabetic retinopathy in the NHS Diabetic Eye Screening Programme*”. The research was supported by the National Institute for Health and Care Research (NIHR) Biomedical Research Centre based at Moorfields Eye Hospital NHS Foundation Trust and UCL Institute of Ophthalmology. The views expressed are those of the author(s) and not necessarily those of the NHS, the NIHR or the Department of Health and Social Care.

## Author contribution statement

All authors contributed to this manuscript. ARR, CE, AT, JA, CGO, SAB, AW conceived the current study, designed the present study and raised funding. RC, JA, LB, SSM, LW collected data for the study and undertook data curation and data management. AOB, AW, JF, RW, RS, NGA prepared data for analyses, created linked phenotypes. ARR and CGO undertook project administration and supervised the project. NGA and AOB analysed data. NGA wrote the first draft of the report, which all authors contributed to and critically appraised both the text and visualisation of the findings. ARR, CGO, NGA had direct access to the data reported in the manuscript. ARR and CGO are responsible for data integrity and will act as guarantors. All authors had full access to all the data in the study and had final responsibility for the decision to submit for publication.

## Acknowledgements

We wish to thank Niall Canavan, Sean Devine and Asif Mirza from the Homerton Healthcare NHS Foundation Trust IT department for their continued support throughout this project.

## Competing interests

None

## The Artificial Intelligence Automated Retinal Image Analysis Systems (ARIAS) Research Group

1. Aaron Lee (Department of Ophthalmology, University of Washington, Seattle, WA, USA)
2. Abraham Olvera-Barrios (NIHR Biomedical Research Centre, Moorfields Eye Hospital NHS Foundation Trust and UCL Institute of Ophthalmology, London, UK)
3. Adnan Tufail (NIHR Biomedical Research Centre, Moorfields Eye Hospital NHS Foundation Trust and UCL Institute of Ophthalmology, London, UK)
4. Alasdair Warwick (NIHR Biomedical Research Centre, Moorfields Eye Hospital NHS Foundation Trust and UCL Institute of Ophthalmology, London, UK)
5. Alicja R Rudnicka (School of Health and Medical Sciences, City St George’s, University of London, London, UK)
6. Catherine Egan (NIHR Biomedical Research Centre, Moorfields Eye Hospital NHS Foundation Trust and UCL Institute of Ophthalmology, London, UK)
7. Charlotte Wahlich (St George’s School of Health and Medical Sciences, City St George’s, University of London, London, UK)
8. Christopher G Owen (School of Health and Medical Sciences, City St George’s, University of London, London, UK)
9. Jiri Fajtl (School of Computer Science and Mathematics, Kingston University, London, UK)
10. John Anderson (Diabetes and Endocrinology, Homerton Healthcare NHS Foundation Trust, London, UK)
11. Lakshmi Chandrasekaran (School of Health and Medical Sciences, City St George’s, University of London, London, UK)
12. Laura Webster, South-East London Diabetic Eye Screening Programme, Guy’s and St Thomas’ NHS Foundation Trust, London, UK
13. Louis Bolter (Diabetes and Endocrinology, Homerton Healthcare NHS Foundation Trust, London, UK)
14. Nayani G Adhikari (School of Health and Medical Sciences, City St George’s, University of London, London, UK)
15. Paolo Remagnino (Department of Computer Science, Durham University, Durham, UK)
16. Roshan Welikala (School of Computer Science and Mathematics, Kingston University, London, UK)
17. Royce Shakespeare (School of Health and Medical Sciences, City St George’s, University of London, London, UK)
18. Ryan Chambers (Diabetes and Endocrinology, Homerton Healthcare NHS Foundation Trust, London, UK)
19. Samantha S Mann, South-East London Diabetic Eye Screening Programme, Guy’s and St Thomas’ NHS Foundation Trust, London, UK
20. Sarah A Barman (School of Computer Science and Mathematics, Kingston University, London, UK)
21. Umar Chaudhry (School of Health and Medical Sciences, City St George’s, University of London, London, UK)

## Notes

### Competing Interest Statement

The authors have declared no competing interest.

### Author Declarations

The NHS Health Research Authority and Health and Care Research Wales gave ethical approval for this study (Integrated Research Application System [IRAS] number: 265637).

