## Supplementary Materials for "Real-world impact of Artificial Intelligence Automated Retinal Image Analysis Systems (ARIAS) on diabetic retinopathy (DR) progression and missed cases of referable DR"

#### Table of Contents

**1. Participant Inclusion** ... **3**

Figure S1: Participant flow chart of Dataset 1 - North-East London (NEL) curated dataset for the analysis of progression rates to referable diabetic retinopathy (DR) for patients that did not have referable DR at baseline appointment. ... 3

Figure S3: Participant flow chart for the analysis of progression rates to referable diabetic retinopathy (DR) for patients that did not have referable DR at baseline appointment for South-East London dataset[1] (SEL – Dataset 3). ... 5

**2. Methods** ... **6**

**UKNSC feature based grading and ETDRS scores** ... 6

Table S1: ETDRS level mapping with UKNSC features for classification of diabetic retinopathy levels. ... 6

**3. Results** ... **8**

Table S2: Baseline socio-demographic characteristics of Dataset 1 - North-East London (NEL) curated dataset (baseline visits between January 2021 to December 2022) from routine digital screening (RDS) pathway, excluding pregnancies at baseline. ... 8

Table S3: Test performance of ARIAS across all screening pathways and within the routine digital screening (RDS) pathway encounters, excluding pregnancies (Dataset 1). All pathway test performance is published.[3] ... 9

Table S4: Socio-demographic for North-East London (NEL - Dataset 2) and South-East London (SEL - Dataset 3) datasets occurred through routine digital screening (RDS) pathway, excluding pregnancies at baseline. ... 10

**Rates of progression from no-referable DR to referable DR** ... 11

Table S5: Diabetic retinopathy (DR) progression rates (%) to referable DR among patients with no DR (R0M0) or background DR without maculopathy (R1M0) at baseline in one or both eyes*, in North-East London (NEL - Dataset 2) and South-East London (SEL - Dataset 3) diabetes eye screening programs. ... 11

Table S6: Dataset 1 - proportion developing (%) referable diabetic retinopathy (DR) within specified time intervals from baseline, among patients with no DR (R0M0) or background DR without maculopathy (R1M0) at baseline, stratified by demographic (baseline visits between January 2021 to December 2022 occurred through routine digital screening (RDS) pathway, excluding pregnancies at baseline.) ... 12

Table S7: Proportion developing (%) referable diabetic retinopathy (DR) within specified time intervals from baseline, among patients with no DR (R0M0) or background DR without maculopathy (R1M0) at baseline, stratified by demographic characteristics, in North-East London (NEL - Dataset 2) and South-East London (SEL - Dataset 3) diabetes eye screening programs. ... 14

Table S8: Dataset 1 - proportion developing (%) referable diabetic retinopathy (DR) for patients with ARIAS test negative results that were human graded as no DR (R0M0) or background DR without maculopathy (R1M0) at baseline in one or both eyes* as per usual DESP pathway. Baseline visits between January 2021 to December 2022 of N=114,432 patients, occurred through routine digital screening (RDS) pathway, excluding pregnancies at baseline. ... 17

**UKNSC feature based grading and ETDRS scores** ... 21

Table S9: Dataset 1 - Distribution of ETDRS severity levels among human-graded (usual DESP pathway) R1M0 encounters. ... 21

Table S10: Dataset 1 - Distribution of ETDRS severity levels among ARIAS test-negative and R1M0 (usual DESP pathway) encounters, by vendor. ... 21

**Impact of ARIAS test negatives and 24-month recall** ... 22

Table S11: Dataset 1 - Referable diabetic retinopathy cases at baseline (usual DESP pathway without ARIAS) for encounters that were also ARIAS test negative: numbers referred, and treatment received. .. 22

### 1. Participant Inclusion

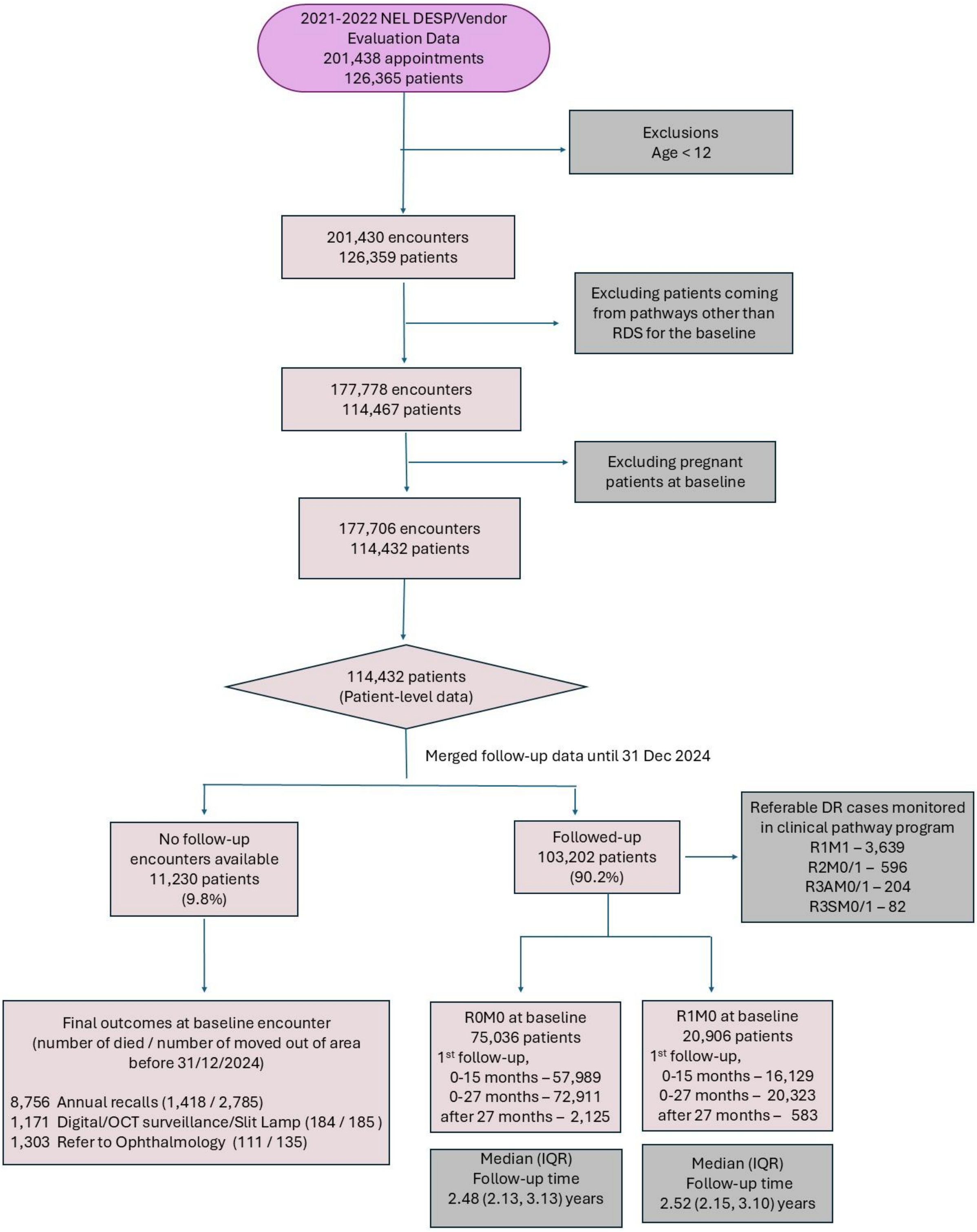

Figure S1: Participant flow chart of Dataset 1 - North-East London (NEL) curated dataset for the analysis of progression rates to referable diabetic retinopathy (DR) for patients that did not have referable DR at baseline appointment.

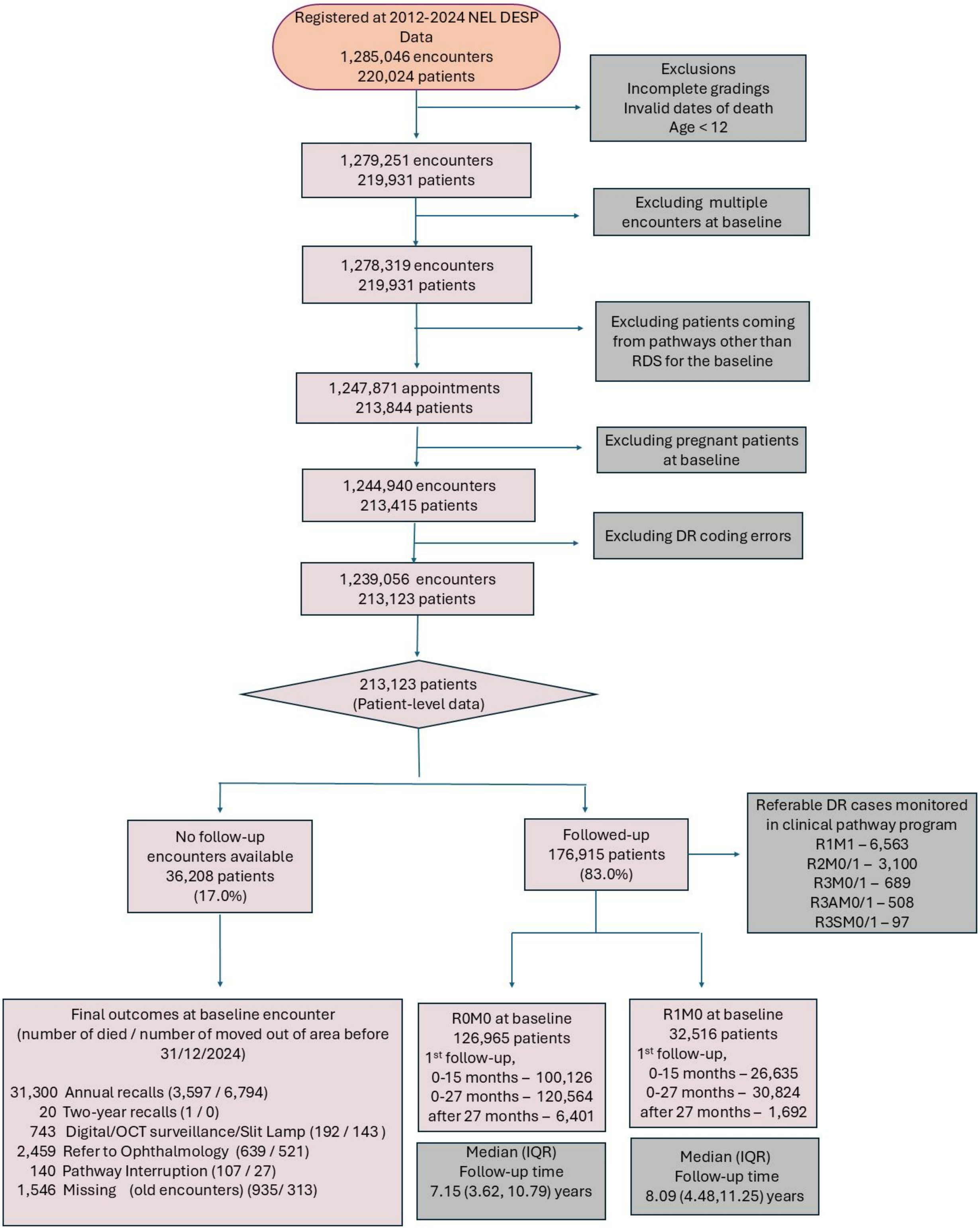

Figure S2: Participant flow chart for the analysis of progression rates to referable diabetic retinopathy (DR) for patients that did not have referable DR at baseline appointment for North-East London dataset (NEL – Dataset 2).

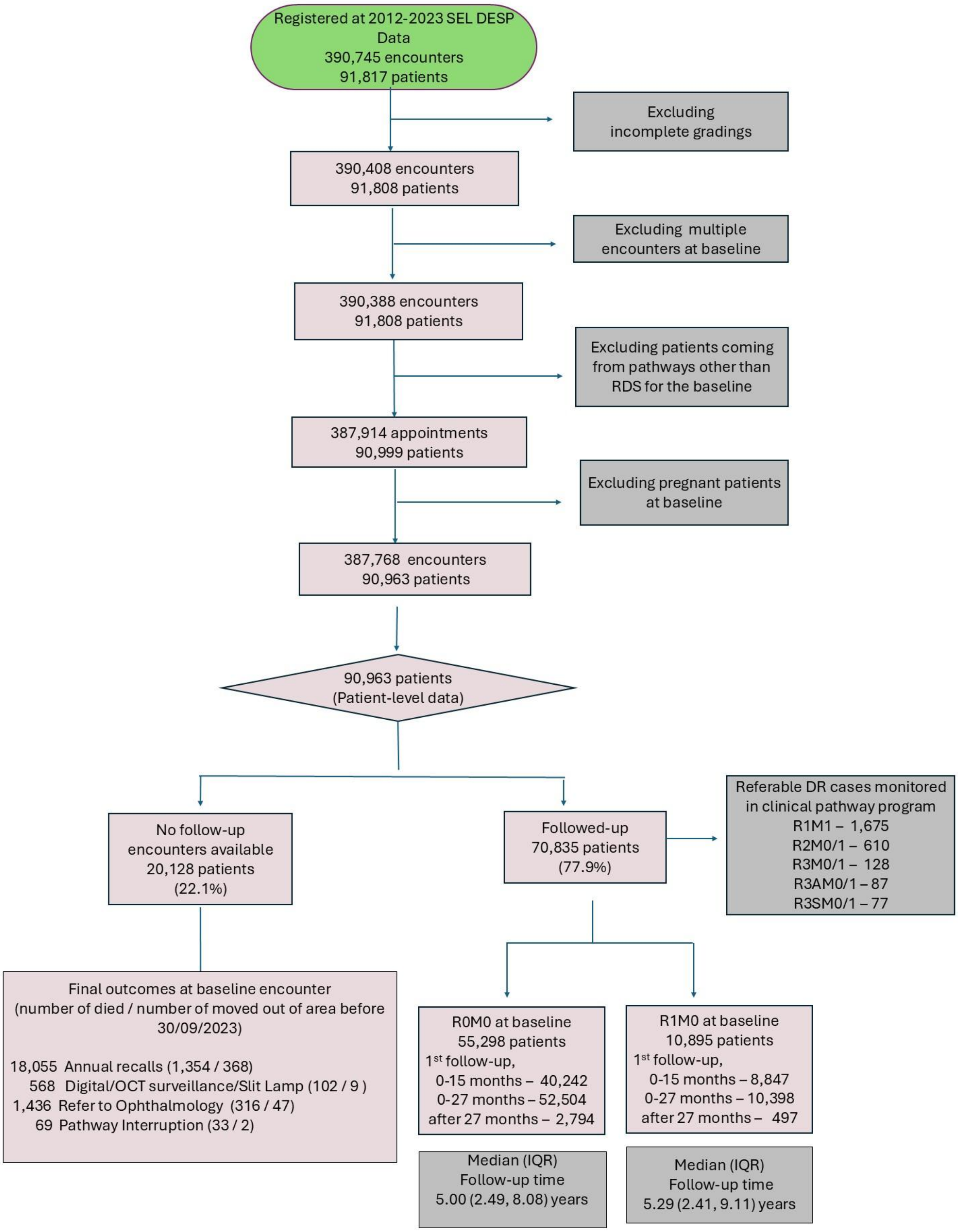

Figure S3: Participant flow chart for the analysis of progression rates to referable diabetic retinopathy (DR) for patients that did not have referable DR at baseline appointment for South-East London dataset[1] (SEL – Dataset 3).

### 2. Methods

#### UKNSC feature based grading and ETDRS scores

The mapping between Early Treatment Diabetic Retinopathy Study (ETDRS) retinopathy scores and the UK National Screening Committee (UKNSC) grading system was performed by assigning ETDRS scores to the most severe retinal feature observed in each eye, adapted from the ETDRS classification of DR as described in Table S1.[2]

Table S1: ETDRS level mapping with UKNSC features for classification of diabetic retinopathy levels.

| | Feature | ETDRS Level | Severity Order |
|---|---|---|---|
| R1 | Microaneurysm(s) | 20 | 1 |
| M0 | Any microaneurysm or haemorrhage within 1DD centre fovea if associated best VA >= 6/12 (VA not diabetic macular oedema) | 20 | 2 |
| R1 | Any exudate in the presence of other features of DR | 35 | 3 |
| | Optical Coherence Tomography (OCT) border Intraretinal cystoid space(s) or thickening in macula and no abnormality of ILM contour | 35 | 4 |
| | OCT poss Intraretinal cystoid spaces retinal thickening or subretinal fluid associated with an abnormality of ILM contour | 35 | 5 |
| | OCT poss Parafoveal thickening >= 1/2 disc area | 35 | 6 |
| | OCT poss Thickening >= 1 disc area within the macula | 35 | 7 |
| | P1 Focal/grid to macula or peripheral scatter | 35 | 8 |
| R1 | Venous loop | 35 | 9 |
| R1 | Retinal haemorrhage(s) | 35 | 10 |
| R1 | Any number of cotton wool spots (CWS) in the presence of other features of DR | 35 | 11 |
| R2 | Venous beading | 43 | 12 |
| R2 | Venous reduplication | 43 | 13 |
| R2 | Multiple blot haemorrhages | 47 | 14 |
| R2 | Intraretinal microvascular abnormality (IRMA) | 53 | 15 |
| R3S | R1 features (from feature-based grading) + peripheral retinal scatter laser | 61 | 16 |
| R3S | Stable R2 features (from feature-based grading) + peripheral retinal scatter laser | 61 | 17 |
| R3S | Stable pre-retinal fibrosis + peripheral retinal scatter laser | 61 | 18 |
| R3S | Stable fibrous proliferation (disc or elsewhere) + peripheral retinal scatter laser | 61 | 19 |
| R3A | New vessels elsewhere (NVE) | 65 | 20 |
| R3A | New vessels on disc (NVD) | 71 | 21 |
| R3A | New pre-retinal or vitreous haemorrhage | 75 | 22 |
| R3A | New pre-retinal fibrosis | 81 | 23 |
| R3A | New tractional retinal detachment | 81 | 24 |
| R3A | Reactivation in a previous stable R3S eye | 81 | 25 |

ETDRS level 35 was further subdivided into 35-high and 35-low. Level 35-high was assigned when cotton wool spots were present or when at least two of the following features were present: haemorrhage, exudate, venous loop, or M1. Level 35-low was assigned when exactly one of these features was present.

After assigning ETDRS levels and selecting the worst feature, the scores were further grouped into the following categories. Proliferative or advanced diabetic retinopathy (R3A/R3S) included ETDRS levels 61–65, 65–71, 71+, and 75+. Pre-proliferative retinopathy (R2) included levels 43–47 and 47–53. Background retinopathy (R1) included level 20 for microaneurysms only, and level 35 for any other R1, macular, OCT, or macular laser feature combinations. Eyes with no diabetic retinopathy features were assigned level 10.

For this analysis, we focused on encounters graded as R1 without maculopathy (R1M0), because R1M0 represents non-referable DR and is therefore eligible to be classified as test negative by ARIAS. In the main manuscript, we showed that progression rates from non-referable DR at baseline to referable DR were consistently lower among ARIAS test-negative encounters than among all encounters with non-referable DR at baseline. To further understand this difference, we examined the distribution of ETDRS scores among encounters with non-referable DR at baseline, and then among the subset that were also ARIAS test negative.

ETDRS mapping was performed for the R1M0 category in each eye. For subsequent analyses, records were collapsed to one observation per screening encounter. When both eyes had valid grades, the higher ETDRS score was used to represent the encounter. Encounters with only one gradable eye were also included, because although the overall screening outcome may be recorded as ungradable, one eye had a valid R1M0 grade and could therefore contribute to the ETDRS distribution. There were 500 such encounters in which one eye was ungradable, and the other eye was graded as R1M0. These encounters are included in Tables S9 and S10 before applying the ARIAS test-negative filter for each vendor.

#### 3. Results

Table S2: Baseline socio-demographic characteristics of Dataset 1 - North-East London (NEL) curated dataset (baseline visits between January 2021 to December 2022) from routine digital screening (RDS) pathway, excluding pregnancies at baseline.

| Baseline characteristics | Count (%) N= 114,432 |
| --- | --- |
| ***Age category*** | |
| <45 | 16,167 (14.1) |
| 45–54 | 24,419 (21.3) |
| 55–64 | 32,004 (28.0) |
| 65–74 | 24,978 (21.8) |
| 75+ | 16,864 (14.7) |
| ***Sex*** | |
| Female | 53,361 (46.6) |
| Male | 61,071 (53.4) |
| ***Ethnicity*** | |
| White | 36,901 (32.2) |
| Black | 17,990 (15.7) |
| South Asian | 44,991 (39.3) |
| Other Asian | 7,844 (6.9) |
| Mixed | 1,624 (1.4) |
| Other | 3,525 (3.1) |
| Unknown | 1,557 (1.4) |
| ***Type of diabetes*** | |
| Type 2 | 106,523 (93.1) |
| Type 1 | 4,133 (3.6) |
| Other/Not specified | 3,776 (3.3) |
| ***IMD quintile*** | |
| 1 (most deprived) | 41706 (36.4) |
| 2 | 20,236 (17.7) |
| 3 | 16,443 (14.4) |
| 4 | 12,745 (11.1) |
| 5 (least deprived) | 22,596 (19.7) |
| Missing | 706 (0.6) |
| ***Level of DR in the worse eye*** | |
| R0M0 | 81,826 (71.5) |
| R1M0 | 23,027 (20.1) |
| R1M1 | 4,275 (3.7) |
| R2M0 | 284 (0.2) |
| R2M1 | 903 (0.8) |
| R3M0 | 280 (0.2) |
| R3M1 | 612 (0.5) |
| Ungradable | 3,225 (2.8) |
| ***Duration of diabetes (years)*** | |
| Median (IQR) | 6.9 (3.0,13.1) |

Table S3: Test performance of ARIAS across all screening pathways and within the routine digital screening (RDS) pathway encounters, excluding pregnancies (Dataset 1). All pathway test performance is published.[3]

| **All pathway (201,438) vs RDS pathway (170,533)** | | | | | | |
|---|---|---|---|---|---|---|
| **Vendor** | | **Sensitivity / Detection rate %** | | | **Screen test positive rates* %** | **PPV % for referable DR** |
| | | **Referable DR** | **R3** | **Any DR** | | |
| A | DRISTi | 87.2 (86.8–87.6) vs 86.6 (85.8–87.3) | 98.7 (98.1–99.1) vs 98.8 (97.9–99.4) | 70.9 (70.5–71.2) vs 64.9 (64.4–65.3) | 44.0 (43.8–44.2) vs 45.6 (45.4–45.9) | 22.1 (21.8–22.3) vs 9.4 (9.1–9.6) |
| B | EyeArt | 98.2 (98.1–98.4) vs 97.8 (97.5–98.1) | 99.4 (98.9–99.7) vs 99.1 (98.2–99.5) | 89.7 (89.5–89.9) vs 86.1 (85.8–86.4) | 39.8 (39.6–40.1) vs 40.6 (40.4–40.9) | 26.1 (25.8–26.3) vs 12.2 (11.9–12.4) |
| C | Eyecheckup | 95.8 (95.5–96.0) vs 96.5 (96.1–96.9) | 97.5 (96.7–98.1) vs 97.4 (96.1–98.2) | 93.4 (93.2–93.6) vs 93.2 (92.9–93.4) | 60.1 (59.9–60.4) vs 61.2 (61.0–61.4) | 18.5 (18.3–18.7) vs 7.7 (7.6–7.9) |
| D | MONA | 84.2 (83.7–84.7) vs 85.7 (85.0–86.5) | 96.8 (95.9–97.5) vs 96.9 (95.7–97.9) | 59.4 (59.0–59.8) vs 51.2 (50.7–51.6) | 13.5 (13.4–13.7) vs 16.4 (16.2–16.5) | 47.0 (46.6–47.5) vs 26.2 (25.7–26.8) |
| E | NEC | 98.7 (98.5–98.8) vs 99.3 (99.1–99.4) | 99.5 (99.1–99.8) vs 99.4 (98.6–99.7) | 97.4 (97.2–97.5) vs 97.4 (97.2–97.5) | 69.5 (69.3–69.7) vs 70.5 (70.3–70.7) | 16.9 (16.7–17.1) vs 6.9 (6.7–7.0) |
| F | OphtAI | 89.8 (89.4–90.1) vs 89.5 (88.9–90.2) | 95.8 (94.8–96.6) vs 96.3 (94.9–97.3) | 75.3 (74.9–75.6) vs 70.3 (69.8–70.7) | 25.5 (25.3–25.7) vs 27.1 (26.9–27.3) | 33.5 (33.1–33.8) vs 16.5 (16.2–16.9) |
| G | Remidio | 87.0 (86.6–87.4) vs 87.3 (86.5–88.0) | 97.1 (94.8–96.6) vs 97.2 (95.9–98.0) | 66.8 (66.4–67.1) vs 59.8 (59.3–60.2) | 19.1(19.0–19.3) vs 21.3 (21.1–21.5) | 39.4 (39.0–39.8) vs 20.6 (20.2–21.0) |
| H | Retmarker | 83.7 (83.2–84.1) vs 84.9 (84.1–85.7) | 97.7 (96.9–98.3) vs 98.0 (96.9–98.7) | 60.4 (60.1–60.8) vs 52.5 (52.0–53.0) | 24.6 (24.4–24.9) vs 27.0 (26.8–27.2) | 32.7 (32.3–33.0) vs 15.8 (15.5–16.1) |

*Screen positive rates are defined as the percentage of all encounters that were ARIAS test positive result. This counts ARIAS test positives in those with or without DR expressed as a percentage of total number screened.

DR – diabetic retinopathy; R3 - proliferative diabetic retinopathy; PPV - positive predictive value

Overall test performance was very similar when considering all screening pathways[3] compared with RDS pathway encounters only. However, the prevalence of referable DR was lower in the RDS-only cohort (4.7% vs 12.2%), resulting in lower screen-positive rates and positive predictive values (PPVs), as expected.

Table S4: Socio-demographic for North-East London (NEL - Dataset 2) and South-East London (SEL - Dataset 3) datasets occurred through routine digital screening (RDS) pathway, excluding pregnancies at baseline.

| **Baseline Characteristics** | **NEL (2012-2024)** | **SEL (2012-2023)** |
| --- | --- | --- |
| | **Count (%) N= 213,123** | **Count (%) N= 90,963** |
| ***Age Category*** | | |
| <45 | 46,300 (21.7) | 16,031 (17.6) |
| 45–54 | 52,229 (24.5) | 21,416 (23.5) |
| 55–64 | 52,777 (24.8) | 24,840 (27.3) |
| 65–74 | 36,535 (17.1) | 16,654 (18.3) |
| 75+ | 25,282 (11.9) | 12,022 (13.2) |
| ***Sex*** | | |
| Female | 96,239 (45.2) | 40,486 (44.5) |
| Male | 116,131 (54.5) | 50,459 (55.5) |
| Missing | 753 (0.4) | 18 (0.0) |
| ***Ethnicity*** | | |
| White | 74,815 (35.1) | 46,420 (51.0) |
| Black | 34,139 (16.0) | 19,751 (21.7) |
| South Asian | 75,697 (35.5) | 6,709 (7.4) |
| Other Asian | 13,793 (6.5) | 6,066 (6.7) |
| Mixed | 3,123 (1.5) | 2,611 (2.9) |
| Other | 6,549 (3.1) | 2,388 (2.6) |
| Unknown | 5,007 (2.3) | 7,018 (7.7) |
| ***Type of Diabetes*** | | |
| Type 2 | 194,673 (91.3) | 83,861 (92.2) |
| Type 1 | 9,360 (4.4) | 5,187 (5.7) |
| Other/Not specified | 9,090 (4.3) | 1,915 (2.1) |
| ***IMD Quintile*** | | |
| 1 (most deprived) | 72,237 (33.9) | 27,468 (30.2) |
| 2 | 39,800 (18.7) | 15,170 (16.7) |
| 3 | 29,925 (14.0) | 20,030 (22.0) |
| 4 | 23,573 (11.1) | 12,568 (13.8) |
| 5 (least deprived) | 35,802 (16.8) | 14,606 (16.1) |
| Missing | 11,786 (5.5) | 1,121 (1.2) |
| ***Level of DR in the worse eye*** | | |
| R0M0 | 153,471 (72.0) | 70,527 (77.5) |
| R1M0 | 37,819 (17.7) | 13,731 (15.1) |
| R1M1 | 7,670 (3.6) | 2,310 (2.5) |
| R2M0 | 1,338 (0.6) | 338 (0.4) |
| R2M1 | 2,804 (1.3) | 763 (0.8) |
| R3M0 | 797 (0.4) | 255 (0.3) |
| R3M1 | 1,627 (0.8) | 388 (0.4) |
| Ungradable | 7,597 (3.6) | 2,651 (2.9) |
| ***Duration of diabetes (years)*** | | |
| Median (IQR) | 1.5 (0.3, 6.6) | 1.0 (0.4, 5.3) |

#### Rates of progression from no-referable DR to referable DR

Table S5: Diabetic retinopathy (DR) progression rates (%) to referable DR among patients with no DR (R0M0) or background DR without maculopathy (R1M0) at baseline in one or both eyes*, in North-East London (NEL - Dataset 2) and South-East London (SEL - Dataset 3) diabetes eye screening programs.

| Progression by subgroups | NEL (2012-2024) | | | | | SEL (2012-2023) | | | | |
|---|---|---|---|---|---|---|---|---|---|---|
| | **N=190,797** | **1 Year (0-15 months)** | | **2 Year (0-27 months)** | | **N=83,944** | **1 Year (0-15 months)** | | **2 Year (0-27 months)** | |
| | | **n** | **Rate% (95% CI)** | **n** | **Rate% (95% CI)** | | **n** | **Rate% (95% CI)** | **n** | **Rate% (95% CI)** |
| Referable DR | | | | | | | | | | |
| Both eyes no DR | 153,047 | 436 | 0.28 (0.26– 0.31) | 1,117 | 0.73 (0.69– 0.77) | 70,255 | 187 | 0.27 (0.23– 0.31) | 393 | 0.56 (0.51– 0.62) |
| One eye DR | 22,285 | 432 | 1.94 (1.76– 2.13) | 924 | 4.15 (3.89– 4.42) | 8,560 | 163 | 1.90 (1.63– 2.22) | 307 | 3.59 (3.20– 4.00) |
| Both eyes DR | 15,465 | 1,400 | 9.05 (8.60– 9.52) | 2,676 | 17.30 (16.71–17.91) | 5,129 | 446 | 8.70 (7.94– 9.50) | 736 | 14.35 (13.40– 15.34) |
| R1M1 | | | | | | | | | | |
| Both eyes no DR | 153,047 | 380 | 0.25 (0.22– 0.27) | 967 | 0.63 (0.59– 0.67) | 70,255 | 171 | 0.24 (0.21– 0.28) | 361 | 0.51 (0.46– 0.57) |
| One eye DR | 22,285 | 382 | 1.71 (1.55– 1.89) | 826 | 3.71 (3.46– 3.96) | 8,560 | 145 | 1.69 (1.43– 1.99) | 276 | 3.22 (2.86– 3.62) |
| Both eyes DR | 15,465 | 1,036 | 6.70 (6.31– 7.10) | 1,909 | 12.34 (11.83–12.87) | 5,129 | 325 | 6.34 (5.69– 7.04) | 539 | 10.51 (9.68–11.38) |
| R2M0/M1 | | | | | | | | | | |
| Both eyes no DR | 153,047 | 29 | 0.02 (0.01– 0.03) | 90 | 0.06 (0.05– 0.07) | 70,255 | 9 | 0.01 (0.01– 0.02) | 15 | 0.02 (0.01– 0.04) |
| One eye DR | 22,285 | 36 | 0.16 (0.11– 0.22) | 77 | 0.35 (0.27– 0.43) | 8,560 | 15 | 0.18 (0.10– 0.29) | 26 | 0.30 (0.20– 0.44) |
| Both eyes DR | 15,465 | 320 | 2.07 (1.85– 2.31) | 650 | 4.20 (3.89– 4.53) | 5,129 | 110 | 2.14 (1.77– 2.58) | 176 | 3.43 (2.95– 3.97) |
| R3M0/M1 | | | | | | | | | | |
| Both eyes no DR | 153,047 | 27 | 0.02 (0.01– 0.03) | 60 | 0.04 (0.03– 0.05) | 70,255 | 7 | 0.01 (0.00– 0.02) | 17 | 0.02 (0.01– 0.04) |
| One eye DR | 22,285 | 14 | 0.06 (0.03– 0.11) | 21 | 0.09 (0.06– 0.14) | 8,560 | 3 | 0.04 (0.01– 0.10) | 5 | 0.06 (0.02– 0.14) |
| Both eyes DR | 15,465 | 44 | 0.28 (0.21– 0.38) | 117 | 0.76 (0.63– 0.91) | 5,129 | 11 | 0.21 (0.11– 0.38) | 21 | 0.41 (0.25– 0.63) |

One-eyed patients excluded.
*Both eyes no DR (R0M0 | R0M0); One eye DR (R1M0 | R0M0); Both eyes DR (R1M0 | R1M0)
N – No. of patients without referrable DR at baseline
n – No. of patients progressed to referable DR
CI – Confidence Interval

Table S6: Dataset 1 - proportion developing (%) referable diabetic retinopathy (DR) within specified time intervals from baseline, among patients with no DR (R0M0) or background DR without maculopathy (R1M0) at baseline, stratified by demographic (baseline visits between January 2021 to December 2022 occurred through routine digital screening (RDS) pathway, excluding pregnancies at baseline.)

| Progression to specified referable DR grade overall | Progression rates from no referable DR at baseline to referable DR | | | | |
|---|---|---|---|---|---|
| | **N** | **1 Year (0-15 months)** | | **2 Year (0-27 months)** | |
| | | **n** | **Rate% (95% CI)** | **n** | **Rate% (95% CI)** |
| Referable DR | 104,853 | 1,939 | 1.85 (1.77– 1.93) | 3,849 | 3.67 (3.56– 3.79) |
| R1M1 | | 1,684 | 1.61 (1.53– 1.68) | 3,224 | 3.07 (2.97– 3.18) |
| R2M0/M1 | | 218 | 0.21 (0.18– 0.24) | 538 | 0.51 (0.47– 0.56) |
| R3M0/M1 | | 37 | 0.04 (0.02– 0.05) | 87 | 0.08 (0.07– 0.10) |
| **Progression rates by sociodemographic subgroups** | | | | | |
| **Age** | | | | | |
| | **Incident referable DR** | | | | |
| <45 | 15,089 | 280 | 1.86 (1.65–2.08) | 587 | 3.89 (3.59–4.21) |
| 45-54 | 22,780 | 465 | 2.04 (1.86–2.23) | 953 | 4.18 (3.93–4.45) |
| 55-64 | 29,419 | 542 | 1.84 (1.69–2.00) | 1,055 | 3.59 (3.38–3.80) |
| 65-74 | 22,742 | 403 | 1.77 (1.60–1.95) | 775 | 3.41 (3.18–3.65) |
| 75+ | 14,823 | 249 | 1.68 (1.48–1.90) | 479 | 3.23 (2.95–3.53) |
| | **Incident R1M1** | | | | |
| <45 | 15,089 | 237 | 1.57 (1.38–1.78) | 476 | 3.15 (2.88–3.45) |
| 45-54 | 22,780 | 403 | 1.77 (1.60–1.95) | 784 | 3.44 (3.21–3.69) |
| 55-64 | 29,419 | 462 | 1.57 (1.43–1.72) | 880 | 2.99 (2.80–3.19) |
| 65-74 | 22,742 | 349 | 1.53 (1.38–1.70) | 657 | 2.89 (2.68–3.11) |
| 75+ | 14,823 | 233 | 1.57 (1.38–1.79) | 427 | 2.88 (2.62–3.16) |
| | **Incident R2M0/M1** | | | | |
| <45 | 15,089 | 37 | 0.25 (0.17–0.34) | 96 | 0.64 (0.52–0.78) |
| 45-54 | 22,780 | 58 | 0.25 (0.19–0.33) | 157 | 0.69 (0.59–0.81) |
| 55-64 | 29,419 | 69 | 0.23 (0.18–0.30) | 146 | 0.50 (0.42–0.58) |
| 65-74 | 22,742 | 42 | 0.18 (0.13–0.25) | 97 | 0.43 (0.35–0.52) |
| 75+ | 14,823 | 12 | 0.08 (0.04–0.14) | 42 | 0.28 (0.20–0.38) |
| | **Incident R3M0/M1** | | | | |
| <45 | 15,089 | 6 | 0.04 (0.01–0.09) | 15 | 0.10 (0.06–0.16) |
| 45-54 | 22,780 | 4 | 0.02 (0.00–0.04) | 12 | 0.05 (0.03–0.09) |
| 55-64 | 29,419 | 11 | 0.04 (0.02–0.07) | 29 | 0.10 (0.07–0.14) |
| 65-74 | 22,742 | 12 | 0.05 (0.03–0.09) | 21 | 0.09 (0.06–0.14) |
| 75+ | 14,823 | 4 | 0.03 (0.01–0.07) | 10 | 0.07 (0.03–0.12) |
| **Sex** | | | | | |
| | **Incident referable DR** | | | | |
| Female | 49,073 | 877 | 1.79 (1.67–1.91) | 1,751 | 3.57 (3.41–3.74) |
| Male | 55,780 | 1,062 | 1.90 (1.79–2.02) | 2,098 | 3.76 (3.60–3.92) |
| | **Incident R1M1** | | | | |
| Female | 49,073 | 779 | 1.59 (1.48–1.70) | 1,504 | 3.06 (2.91–3.22) |
| Male | 55,780 | 905 | 1.62 (1.52–1.73) | 1,720 | 3.08 (2.94–3.23) |
| | **Incident R2M0/M1** | | | | |
| Female | 49,073 | 82 | 0.17 (0.13–0.21) | 205 | 0.42 (0.36–0.48) |
| Male | 55,780 | 136 | 0.24 (0.20–0.29) | 333 | 0.60 (0.53–0.66) |
| | **Incident R3M0/M1** | | | | |

| | | | | | |
|---|---|---|---|---|---|
| Female | 49,073 | 16 | 0.03 (0.02–0.05) | 42 | 0.09 (0.06–0.12) |
| Male | 55,780 | 21 | 0.04 (0.02–0.06) | 45 | 0.08 (0.06–0.11) |
| **Ethnicity** | | | | | |
| | **Incident referable DR** | | | | |
| White | 33,913 | 498 | 1.47 (1.34–1.60) | 981 | 2.89 (2.72–3.08) |
| Black | 16,244 | 392 | 2.41 (2.18–2.66) | 724 | 4.46 (4.14–4.79) |
| South Asian | 41,317 | 792 | 1.92 (1.79–2.05) | 1,659 | 4.02 (3.83–4.21) |
| | **Incident R1M1** | | | | |
| White | 33,913 | 414 | 1.22 (1.11–1.34) | 782 | 2.31 (2.15–2.47) |
| Black | 16,244 | 341 | 2.10 (1.88–2.33) | 620 | 3.82 (3.53–4.12) |
| South Asian | 41,317 | 699 | 1.69 (1.57–1.82) | 1,414 | 3.42 (3.25–3.60) |
| | **Incident R2M0/M1** | | | | |
| White | 33,913 | 66 | 0.19 (0.15–0.25) | 167 | 0.49 (0.42–0.57) |
| Black | 16,244 | 44 | 0.27 (0.20–0.36) | 89 | 0.55 (0.44–0.67) |
| South Asian | 41,317 | 83 | 0.20 (0.16–0.25) | 212 | 0.51 (0.45–0.59) |
| | **Incident R3M0/M1** | | | | |
| White | 33,913 | 18 | 0.05 (0.03–0.08) | 32 | 0.09 (0.06–0.13) |
| Black | 16,244 | 7 | 0.04 (0.02–0.09) | 15 | 0.09 (0.05–0.15) |
| South Asian | 41,317 | 10 | 0.02 (0.01–0.04) | 33 | 0.08 (0.05–0.11) |

N – No. of patients without referrable DR at baseline

n – No. of incidence cases of specified DR grade

CI – Confidence Interval

Table S7: Proportion developing (%) referable diabetic retinopathy (DR) within specified time intervals from baseline, among patients with no DR (R0M0) or background DR without maculopathy (R1M0) at baseline, stratified by demographic characteristics, in North-East London (NEL - Dataset 2) and South-East London (SEL - Dataset 3) diabetes eye screening programs.

| **Progression by specified subgroups** | **NEL (2012-2024)** | | | | | **SEL (2012-2023)** | | | | |
|---|---|---|---|---|---|---|---|---|---|---|
| | **N** | **1 Year (0-15 months)** | | **2 Year (0-27 months)** | | **N** | **1 Year (0-15 months)** | | **2 Year (0-27 months)** | |
| | | **n** | **Rate% (95% CI)** | **n** | **Rate% (95% CI)** | | **n** | **Rate% (95% CI)** | **n** | **Rate% (95% CI)** |
| Referable DR | 191,290 | 2,278 | 1.19 (1.14– 1.24) | 4,728 | 2.47(2.40– 2.54) | 84,258 | 797 | 0.95 (0.88– 1.01) | 1,441 | 1.71 (1.62– 1.80) |
| R1M1 | | 1,806 | 0.94 (0.90– 0.99) | 3,711 | 1.94 (1.88– 2.00) | | 641 | 0.76 (0.70– 0.82) | 1,180 | 1.40 (1.32– 1.48) |
| R2M0/M1 | | 386 | 0.20 (0.18– 0.22) | 818 | 0.43 (0.40– 0.46) | | 134 | 0.16 (0.13– 0.19) | 217 | 0.26 (0.22– 0.29) |
| R3M0/M1 | | 86 | 0.04 (0.04– 0.06) | 199 | 0.10 (0.09– 0.12) | | 22 | 0.03 (0.02– 0.04) | 44 | 0.05 (0.04– 0.07) |
| **Age** | | | | | | | | | | |
| Referable DR | | | | | | | | | | |
| <45 | 43,353 | 531 | 1.22 (1.12–1.33) | 1,124 | 2.59 (2.45–2.75) | 14,993 | 155 | 1.03 (0.88–1.21) | 305 | 2.03 (1.81–2.27) |
| 45-54 | 48,050 | 564 | 1.17 (1.08–1.27) | 1,251 | 2.60 (2.46–2.75) | 20,105 | 206 | 1.02 (0.89–1.17) | 366 | 1.82 (1.64–2.01) |
| 55-64 | 47,519 | 529 | 1.11 (1.02–1.21) | 1,118 | 2.35 (2.22–2.49) | 23,270 | 186 | 0.80 (0.69–0.92) | 347 | 1.49 (1.34–1.66) |
| 65-74 | 31,869 | 386 | 1.21 (1.09–1.34) | 737 | 2.31 (2.15–2.48) | 15,360 | 155 | 1.01 (0.86–1.18) | 241 | 1.57 (1.38–1.78) |
| 75+ | 20,499 | 268 | 1.31 (1.16–1.47) | 498 | 2.43 (2.22–2.65) | 10,530 | 95 | 0.90 (0.73–1.10) | 182 | 1.73 (1.49–2.00) |
| R1M1 | | | | | | | | | | |
| <45 | 43,353 | 420 | 0.97 (0.88–1.07) | 890 | 2.05 (1.92–2.19) | 14,993 | 120 | 0.80 (0.66–0.96) | 247 | 1.65 (1.45–1.86) |
| 45-54 | 48,050 | 470 | 0.98 (0.89–1.07) | 1,001 | 2.08 (1.96–2.21) | 20,105 | 170 | 0.85 (0.72–0.98) | 297 | 1.48 (1.32–1.65) |
| 55-64 | 47,519 | 409 | 0.86 (0.78–0.95) | 867 | 1.82 (1.71–1.95) | 23,270 | 153 | 0.66 (0.56–0.77) | 283 | 1.22 (1.08–1.37) |
| 65-74 | 31,869 | 296 | 0.93 (0.83–1.04) | 560 | 1.76 (1.62–1.91) | 15,360 | 116 | 0.76 (0.62–0.91) | 191 | 1.24 (1.07–1.43) |
| 75+ | 20,499 | 211 | 1.03 (0.90–1.18) | 393 | 1.92 (1.73–2.11) | 10,530 | 82 | 0.78 (0.62–0.97) | 162 | 1.54 (1.31–1.79) |
| R2M0/M1 | | | | | | | | | | |
| <45 | 43,353 | 96 | 0.22 (0.18–0.27) | 195 | 0.45 (0.39–0.52) | 14,993 | 31 | 0.21 (0.14–0.29) | 51 | 0.34 (0.25–0.45) |
| 45-54 | 48,050 | 77 | 0.16 (0.13–0.20) | 207 | 0.43 (0.37–0.49) | 20,105 | 33 | 0.16 (0.11–0.23) | 60 | 0.30 (0.23–0.38) |
| 55-64 | 47,519 | 97 | 0.20 (0.17–0.25) | 204 | 0.43 (0.37–0.49) | 23,270 | 31 | 0.13 (0.09–0.19) | 54 | 0.23 (0.17–0.30) |
| 65-74 | 31,869 | 72 | 0.23 (0.18–0.28) | 137 | 0.43 (0.36–0.51) | 15,360 | 29 | 0.19 (0.13–0.27) | 36 | 0.23 (0.16–0.32) |
| 75+ | 20,499 | 44 | 0.21 (0.16–0.29) | 75 | 0.37 (0.29–0.46) | 10,530 | 10 | 0.09 (0.05–0.17) | 16 | 0.15 (0.09–0.25) |

| | | | | | | | | | | |
|---|---|---|---|---|---|---|---|---|---|---|
| R3M0/M1 | | | | | | | | | | |
| <45 | 43,353 | 15 | 0.03 (0.02–0.06) | 39 | 0.09 (0.06–0.12) | 14,993 | 4 | 0.03 (0.01–0.07) | 7 | 0.05 (0.02–0.10) |
| 45-54 | 48,050 | 17 | 0.04 (0.02–0.06) | 43 | 0.09 (0.06–0.12) | 20,105 | 3 | 0.01 (0.00–0.04) | 9 | 0.04 (0.02–0.08) |
| 55-64 | 47,519 | 23 | 0.05 (0.03–0.07) | 47 | 0.10 (0.07–0.13) | 23,270 | 2 | 0.01 (0.00–0.03) | 10 | 0.04 (0.02–0.08) |
| 65-74 | 31,869 | 18 | 0.06 (0.03–0.09) | 40 | 0.13 (0.09–0.17) | 15,360 | 10 | 0.07 (0.03–0.12) | 14 | 0.09 (0.05–0.15) |
| 75+ | 20,499 | 13 | 0.06 (0.03–0.11) | 30 | 0.15 (0.10–0.21) | 10,530 | 3 | 0.03 (0.01–0.08) | 4 | 0.04 (0.01–0.10) |
| **Sex** | | | | | | | | | | |
| Referable DR | | | | | | | | | | |
| Female | 86,706 | 957 | 1.10 (1.04–1.18) | 1,999 | 2.31 (2.21–2.41) | 37,641 | 296 | 0.79 (0.70–0.88) | 556 | 1.48 (1.36–1.60) |
| Male | 103,876 | 1,320 | 1.27 (1.20–1.34) | 2,728 | 2.63 (2.53–2.73) | 46,604 | 499 | 1.07 (0.98–1.17) | 883 | 1.89 (1.77–2.02) |
| R1M1 | | | | | | | | | | |
| Female | 86,706 | 765 | 0.88 (0.82–0.95) | 1,587 | 1.83 (1.74–1.92) | 37,641 | 244 | 0.65 (0.57–0.73) | 469 | 1.25 (1.14–1.36) |
| Male | 103,876 | 1,040 | 1.00 (0.94–1.06) | 2,123 | 2.04 (1.96–2.13) | 46,604 | 395 | 0.85 (0.77–0.94) | 709 | 1.52 (1.41–1.64) |
| R2M0/M1 | | | | | | | | | | |
| Female | 86,706 | 154 | 0.18 (0.15–0.21) | 323 | 0.37 (0.33–0.42) | 37,641 | 42 | 0.11 (0.08–0.15) | 71 | 0.19 (0.15–0.24) |
| Male | 103,876 | 232 | 0.22 (0.20–0.25) | 495 | 0.48 (0.44–0.52) | 46,604 | 92 | 0.20 (0.16–0.24) | 146 | 0.31 (0.26–0.37) |
| R3M0/M1 | | | | | | | | | | |
| Female | 86,706 | 38 | 0.04 (0.03–0.06) | 89 | 0.10 (0.08–0.13) | 37,641 | 10 | 0.03 (0.01–0.05) | 16 | 0.04 (0.02–0.07) |
| Male | 103,876 | 48 | 0.05 (0.03–0.06) | 110 | 0.11 (0.09–0.13) | 46,604 | 12 | 0.03 (0.01–0.04) | 28 | 0.06 (0.04–0.09) |
| **Ethnicity** | | | | | | | | | | |
| Referable DR | | | | | | | | | | |
| White | 67,980 | 680 | 1.00 (0.93–1.08) | 1,410 | 2.07 (1.97–2.18) | 43,622 | 370 | 0.85 (0.76–0.94) | 674 | 1.55 (1.43–1.67) |
| Black | 29,647 | 438 | 1.48 (1.34–1.62) | 923 | 3.11 (2.92–3.32) | 18,095 | 166 | 0.92 (0.78–1.07) | 313 | 1.73 (1.54–1.93) |
| South Asian | 68,466 | 861 | 1.26 (1.18–1.34) | 1,798 | 2.63 (2.51–2.75) | 6,183 | 70 | 1.13 (0.88–1.43) | 128 | 2.07 (1.73–2.46) |
| R1M1 | | | | | | | | | | |
| White | 67,980 | 496 | 0.73 (0.67–0.80) | 1,032 | 1.52 (1.43–1.61) | 43,622 | 283 | 0.65 (0.58–0.73) | 529 | 1.21 (1.11–1.32) |
| Black | 29,647 | 371 | 1.25 (1.13–1.38) | 769 | 2.59 (2.42–2.78) | 18,095 | 142 | 0.78 (0.66–0.92) | 271 | 1.50 (1.33–1.69) |
| South Asian | 68,466 | 701 | 1.02 (0.95–1.10) | 1,449 | 2.12 (2.01–2.23) | 6,183 | 59 | 0.95 (0.73–1.23) | 107 | 1.73 (1.42–2.09) |
| R2M0/M1 | | | | | | | | | | |
| White | 67,980 | 150 | 0.22 (0.19–0.26) | 303 | 0.45 (0.40–0.50) | 43,622 | 79 | 0.18 (0.14–0.23) | 125 | 0.29 (0.24–0.34) |
| Black | 29,647 | 56 | 0.19 (0.14–0.25) | 126 | 0.43 (0.35–0.51) | 18,095 | 20 | 0.11 (0.07–0.17) | 33 | 0.18 (0.13–0.26) |
| South Asian | 68,466 | 131 | 0.19 (0.16–0.23) | 282 | 0.41 (0.37–0.46) | 6,183 | 5 | 0.08 (0.03–0.19) | 13 | 0.21 (0.11–0.36) |

| | | | | | | | | | | |
|---|---|---|---|---|---|---|---|---|---|---|
| R3M0/M1 | | | | | | | | | | |
| White | 67,980 | 34 | 0.05 (0.03–0.07) | 75 | 0.11 (0.09–0.14) | 43,622 | 8 | 0.02 (0.01–0.04) | 20 | 0.05 (0.03–0.07) |
| Black | 29,647 | 11 | 0.04 (0.02–0.07) | 28 | 0.09 (0.06–0.14) | 18,095 | 4 | 0.02 (0.01–0.06) | 9 | 0.05 (0.02–0.09) |
| South Asian | 68,466 | 29 | 0.04 (0.03–0.06) | 67 | 0.10 (0.08–0.12) | 6,183 | 6 | 0.10 (0.04–0.21) | 8 | 0.13 (0.06–0.25) |

*Sex data were missing for 708 cases in NEL and 13 cases in SEL among individuals with non-referable DR at baseline.

N – No. of patients without referrable DR at baseline
n – No. of incident cases of specified DR grade
CI – Confidence Interval

Table S8: Dataset 1 - proportion developing (%) referable diabetic retinopathy (DR) for patients with ARIAS test negative results that were human graded as no DR (R0M0) or background DR without maculopathy (R1M0) at baseline in one or both eyes* as per usual DESP pathway. Baseline visits between January 2021 to December 2022 of N=114,432 patients, occurred through routine digital screening (RDS) pathway, excluding pregnancies at baseline.

| **Baseline DR grade subgroup** | **Progression rates from no referable DR at baseline to referable DR** | | | | |
|---|---|---|---|---|---|
| | N | **1 Year (0-15 months)** | | **2 Year (0-27 months)** | |
| | | **N** | **Rate% (95% CI)** | **n** | **Rate% (95% CI)** |
| **Vendor A (DRISTi)** | | | | | |
| | **Incident referable DR** | | | | |
| **Overall** | 61,446 | 631 | 1.03 (0.95–1.11) | 1,348 | 2.19 (2.08–2.31) |
| Both eyes no DR | 51,967 | 245 | 0.47 (0.41–0.53) | 552 | 1.06 (0.98–1.15) |
| One eye DR | 6,556 | 173 | 2.64 (2.26–3.06) | 376 | 5.74 (5.18–6.33) |
| Both eyes DR | 2,923 | 213 | 7.29 (6.37–8.29) | 420 | 14.37 (13.12–15.69) |
| | **Incident R1M1** | | | | |
| Both eyes no DR | 51,967 | 230 | 0.44 (0.39–0.50) | 512 | 0.99 (0.90–1.07) |
| One eye DR | 6,556 | 169 | 2.58 (2.21–2.99) | 354 | 5.40 (4.86–5.97) |
| Both eyes DR | 2,923 | 194 | 6.64 (5.76–7.60) | 374 | 12.80 (11.60–14.06) |
| | **Incident R2M0/M1** | | | | |
| Both eyes no DR | 51,967 | 9 | 0.02 (0.01–0.03) | 26 | 0.05 (0.03–0.07) |
| One eye DR | 6,556 | 4 | 0.06 (0.02–0.16) | 21 | 0.32 (0.20–0.49) |
| Both eyes DR | 2,923 | 17 | 0.58 (0.34–0.93) | 41 | 1.40 (1.01–1.90) |
| | **Incident R3M0/M1** | | | | |
| Both eyes no DR | 51,967 | 6 | 0.01 (0.00–0.03) | 14 | 0.03 (0.01–0.05) |
| One eye DR | 6,556 | 0 | 0.00 (0.00–0.06) | 1 | 0.02 (0.00–0.08) |
| Both eyes DR | 2,923 | 2 | 0.07 (0.01–0.25) | 5 | 0.17 (0.06–0.40) |
| **Vendor B (EyeArt)** | | | | | |
| | **Incident referable DR** | | | | |
| **Overall** | 66,973 | 275 | 0.41 (0.36–0.46) | 642 | 0.96 (0.89–1.04) |
| Both eyes no DR | 63,203 | 221 | 0.35 (0.31–0.40) | 537 | 0.85 (0.78–0.92) |
| One eye DR | 3,242 | 40 | 1.23 (0.88–1.68) | 84 | 2.59 (2.07–3.20) |
| Both eyes DR | 528 | 14 | 2.65 (1.46–4.41) | 21 | 3.98 (2.48–6.02) |
| | **Incident R1M1** | | | | |
| Both eyes no DR | 63,203 | 214 | 0.34 (0.29–0.39) | 511 | 0.81 (0.74–0.88) |
| One eye DR | 3,242 | 38 | 1.17 (0.83–1.61) | 77 | 2.38 (1.88–2.96) |
| Both eyes DR | 528 | 14 | 2.65 (1.46–4.41) | 20 | 3.79 (2.33–5.79) |
| | **Incident R2M0/M1** | | | | |
| Both eyes no DR | 63,203 | 2 | 0.00 (0.00–0.01) | 16 | 0.03 (0.01–0.04) |
| One eye DR | 3,242 | 2 | 0.06 (0.01–0.22) | 5 | 0.15 (0.05–0.36) |
| Both eyes DR | 528 | 0 | 0.00 (0.00–0.70) | 1 | 0.19 (0.00–1.05) |
| | **Incident R3M0/M1** | | | | |
| Both eyes no DR | 63,203 | 5 | 0.01 (0.00–0.02) | 10 | 0.02 (0.01–0.03) |
| One eye DR | 3,242 | 0 | 0.00 (0.00–0.11) | 2 | 0.06 (0.01–0.22) |
| Both eyes DR | 528 | 0 | 0.00 (0.00–0.70) | 0 | 0.00 (0.00–0.70) |
| **Vendor C (Eyecheckup)** | | | | | |
| | **Incident referable DR** | | | | |
| **Overall** | 44,290 | 180 | 0.41 (0.35–0.47) | 461 | 1.04 (0.95–1.14) |

| | | | | | |
|---|---|---|---|---|---|
| Both eyes no DR | 42,551 | 139 | 0.33 (0.27–0.39) | 367 | 0.86 (0.78–0.95) |
| One eye DR | 1,479 | 30 | 2.03 (1.37–2.88) | 72 | 4.87 (3.83–6.09) |
| Both eyes DR | 260 | 11 | 4.23 (2.13–7.44) | 22 | 8.46 (5.38–12.53) |
| | **Incident R1M1** | | | | |
| Both eyes no DR | 42,551 | 134 | 0.31 (0.26–0.37) | 821 | 0.82 (0.73–0.91) |
| One eye DR | 1,479 | 30 | 2.03 (1.37–2.88) | 688 | 4.46 (3.47–5.64) |
| Both eyes DR | 260 | 9 | 3.46 (1.59–6.47) | 1,543 | 7.31 (4.46–11.18) |
| | **Incident R2M0/M1** | | | | |
| Both eyes no DR | 42,551 | 0 | 0.00 (0.00–0.01) | 71 | 0.02 (0.01–0.04) |
| One eye DR | 1,479 | 0 | 0.00 (0.00–0.25) | 65 | 0.27 (0.07–0.69) |
| Both eyes DR | 260 | 2 | 0.77 (0.09–2.75) | 587 | 1.15 (0.24–3.33) |
| | **Incident R3M0/M1** | | | | |
| Both eyes no DR | 42,551 | 5 | 0.01 (0.00–0.03) | 42 | 0.02 (0.01–0.04) |
| One eye DR | 1,479 | 0 | 0.00 (0.00–0.25) | 16 | 0.14 (0.02–0.49) |
| Both eyes DR | 260 | 0 | 0.00 (0.00–1.41) | 99 | 0.00 (0.00–1.41) |
| **Vendor D (MONA)** | | | | | |
| | **Incident referable DR** | | | | |
| **Overall** | 91,896 | 788 | 0.86 (0.80–0.92) | 1,676 | 1.82 (1.74–1.91) |
| Both eyes no DR | 78,839 | 333 | 0.42 (0.38–0.47) | 808 | 1.02 (0.96–1.10) |
| One eye DR | 9,483 | 247 | 2.60 (2.29–2.95) | 487 | 5.14 (4.70–5.60) |
| Both eyes DR | 3,574 | 208 | 5.82 (5.07–6.64) | 380 | 10.63 (9.64–11.69) |
| | **Incident R1M1** | | | | |
| Both eyes no DR | 78,839 | 320 | 0.41 (0.36–0.45) | 764 | 0.97 (0.90–1.04) |
| One eye DR | 9,483 | 239 | 2.52 (2.21–2.86) | 459 | 4.84 (4.42–5.29) |
| Both eyes DR | 3,574 | 201 | 5.62 (4.89–6.43) | 358 | 10.02 (9.05–11.05) |
| | **Incident R2M0/M1** | | | | |
| Both eyes no DR | 78,839 | 8 | 0.01 (0.00–0.02) | 32 | 0.04 (0.03–0.06) |
| One eye DR | 9,483 | 5 | 0.05 (0.02–0.12) | 22 | 0.23 (0.15–0.35) |
| Both eyes DR | 3,574 | 3 | 0.08 (0.02–0.25) | 15 | 0.42 (0.24–0.69) |
| | **Incident R3M0/M1** | | | | |
| Both eyes no DR | 78,839 | 5 | 0.01 (0.00–0.01) | 12 | 0.02 (0.01–0.03) |
| One eye DR | 9,483 | 3 | 0.03 (0.01–0.09) | 6 | 0.06 (0.02–0.14) |
| Both eyes DR | 3,574 | 4 | 0.11 (0.03–0.29) | 7 | 0.20 (0.08–0.40) |
| **Vendor E (NEC)** | | | | | |
| | **Incident referable DR** | | | | |
| **Overall** | 33,645 | n=107 | 0.32 (0.26–0.38) | 281 | 0.84 (0.74–0.94) |
| Both eyes no DR | 32,930 | 98 | 0.30 (0.24–0.36) | 261 | 0.79 (0.70–0.89) |
| One eye DR | 627 | 7 | 1.12 (0.45–2.29) | 16 | 2.55 (1.47–4.11) |
| Both eyes DR | 88 | 2 | 2.27 (0.28–7.97) | 4 | 4.55 (1.25–11.23) |
| **Vendor F (Remidio)** | **Incident R1M1** | | | | |
| <br>Both eyes no DR<br>One eye DR<br>Both eyes DR | <br>32,930<br>627<br>88 | <br>94<br>7<br>2 | <br>0.29 (0.23–0.35)<br>1.12 (0.45–2.29)<br>2.27 (0.28–7.97) | <br>249<br>16<br>4 | 0.76 (0.67–0.86)<br>2.55 (1.47–4.11)<br>4.55 (1.25–11.23) |
| | **Incident R2M0/M1** | | | | |
| Both eyes no DR | 32,930 | 1 | 0.00 (0.00–0.02) | 6 | 0.02 (0.01–0.04) |
| One eye DR | 627 | 0 | 0.00 (0.00–0.59) | 0 | 0.00 (0.00–0.59) |
| Both eyes DR | 88 | 0 | 0.00 (0.00–4.11) | 0 | 0.00 (0.00–4.11) |

| | | | | | |
|---|---|---|---|---|---|
| | **Incident R3M0/M1** | | | | |
| Both eyes no DR | 32,930 | 3 | 0.01 (0.00–0.03) | 6 | 0.02 (0.01–0.04) |
| One eye DR | 627 | 0 | 0.00 (0.00–0.59) | 0 | 0.00 (0.00–0.59) |
| Both eyes DR | 88 | 0 | 0.00 (0.00–4.11) | 0 | 0.00 (0.00–4.11) |
| **Vendor F (OphtAI)** | | | | | |
| | **Incident referable DR** | | | | |
| **Overall** | 81,197 | 602 | 0.74 (0.68–0.80) | 1,245 | 1.53 (1.45–1.62) |
| Both eyes no DR | 73,246 | 312 | 0.43 (0.38–0.48) | 737 | 1.01 (0.94–1.08) |
| One eye DR | 6,107 | 154 | 2.52 (2.14–2.95) | 293 | 4.80 (4.28–5.36) |
| Both eyes DR | 1,844 | 136 | 7.38 (6.22–8.66) | 215 | 11.66 (10.23–13.21) |
| | **Incident R1M1** | | | | |
| Both eyes no DR | 73,246 | 297 | 0.41 (0.36–0.45) | 688 | 0.94 (0.87–1.01) |
| One eye DR | 6,107 | 149 | 2.44 (2.07–2.86) | 273 | 4.47 (3.97–5.02) |
| Both eyes DR | 1,844 | 127 | 6.89 (5.77–8.14) | 196 | 10.63 (9.26–12.13) |
| | **Incident R2M0/M1** | | | | |
| Both eyes no DR | 73,246 | 9 | 0.01 (0.01–0.02) | 34 | 0.05 (0.03–0.06) |
| One eye DR | 6,107 | 5 | 0.08 (0.03–0.19) | 18 | 0.29 (0.17–0.47) |
| Both eyes DR | 1,844 | 7 | 0.38 (0.15–0.78) | 16 | 0.87 (0.50–1.41) |
| | **Incident R3M0/M1** | | | | |
| Both eyes no DR | 73,246 | 6 | 0.01 (0.00–0.02) | 15 | 0.02 (0.01–0.03) |
| One eye DR | 6,107 | 0 | 0.00 (0.00–0.06) | 2 | 0.03 (0.00–0.12) |
| Both eyes DR | 1,844 | 2 | 0.11 (0.01–0.39) | 3 | 0.16 (0.03–0.47) |
| **Vendor G (Remidio)** | | | | | |
| | **Incident referable DR** | | | | |
| **Overall** | 87,041 | 650 | 0.75 (0.69–0.81) | 1,440 | 1.65 (1.57–1.74) |
| Both eyes no DR | 76,329 | 325 | 0.43 (0.38–0.47) | 793 | 1.04 (0.97–1.11) |
| One eye DR | 8,118 | 178 | 2.19 (1.89–2.54) | 386 | 4.75 (4.30–5.24) |
| Both eyes DR | 2,594 | 147 | 5.67 (4.81–6.63) | 260 | 10.02 (8.89–11.24) |
| | **Incident R1M1** | | | | |
| Both eyes no DR | 76,329 | 311 | 0.41 (0.36–0.46) | 747 | 0.98 (0.91–1.05) |
| One eye DR | 8,118 | 172 | 2.12 (1.82–2.46) | 362 | 4.46 (4.02–4.93) |
| Both eyes DR | 2,594 | 138 | 5.32 (4.49–6.25) | 242 | 9.33 (8.24–10.51) |
| | **Incident R2M0/M1** | | | | |
| Both eyes no DR | 76,329 | 9 | 0.01 (0.01–0.02) | 31 | 0.04 (0.03–0.06) |
| One eye DR | 8,118 | 4 | 0.05 (0.01–0.13) | 19 | 0.23 (0.14–0.37) |
| Both eyes DR | 2,594 | 7 | 0.27 (0.11–0.56) | 13 | 0.50 (0.27–0.86) |
| | **Incident R3M0/M1** | | | | |
| Both eyes no DR | 76,329 | 5 | 0.01 (0.00–0.02) | 15 | 0.02 (0.01–0.03) |
| One eye DR | 8,118 | 2 | 0.02 (0.00–0.09) | 5 | 0.06 (0.02–0.14) |
| Both eyes DR | 2,594 | 2 | 0.08 (0.01–0.28) | 5 | 0.19 (0.06–0.45) |
| **Vendor H (Retmarker)** | | | | | |
| | **Incident referable DR** | | | | |
| **Overall** | 81,199 | 777 | 0.96 (0.89–1.03) | 1,683 | 2.07 (1.98–2.17) |
| Both eyes no DR | 68,472 | 309 | 0.45 (0.40–0.50) | 748 | 1.09 (1.02–1.17) |
| One eye DR | 8,844 | 221 | 2.50 (2.18–2.85) | 455 | 5.14 (4.69–5.63) |
| Both eyes DR | 3,883 | 247 | 6.36 (5.61–7.17) | 480 | 12.36 (11.34–13.44) |
| | **Incident R1M1** | | | | |

| | | | | | |
|---|---|---|---|---|---|
| Both eyes no DR | 68,472 | 296 | 0.43 (0.38–0.48) | 703 | 1.03 (0.95–1.11) |
| One eye DR | 8,844 | 211 | 2.39 (2.08–2.73) | 414 | 4.68 (4.25–5.14) |
| Both eyes DR | 3,883 | 229 | 5.90 (5.18–6.69) | 420 | 10.82 (9.86–11.84) |
| | **Incident R2M0/M1** | | | | |
| Both eyes no DR | 68,472 | 8 | 0.01 (0.01–0.02) | 33 | 0.05 (0.03–0.07) |
| One eye DR | 8,844 | 7 | 0.08 (0.03–0.16) | 35 | 0.40 (0.28–0.55) |
| Both eyes DR | 3,883 | 14 | 0.36 (0.20–0.60) | 49 | 1.26 (0.93–1.66) |
| | **Incident R3M0/M1** | | | | |
| Both eyes no DR | 68,472 | 5 | 0.01 (0.00–0.02) | 12 | 0.02 (0.01–0.03) |
| One eye DR | 8,844 | 3 | 0.03 (0.01–0.10) | 6 | 0.07 (0.02–0.15) |
| Both eyes DR | 3,883 | 4 | 0.10 (0.03–0.26) | 11 | 0.28 (0.14–0.51) |

*Both eyes no DR (R0M0 | R0M0); One eye DR (R1M0 | R0M0); Both eyes DR (R1M0 | R1M0) and one-eyed graded patients were excluded.

N – No. of patients without referrable DR at baseline
n – No. of incident cases of specified DR grade
CI – Confidence Interval

#### UKNSC feature based grading and ETDRS scores

In the human grading pathway, encounters graded as UKNSC R1M0 mapped predominantly to ETDRS levels 20, 35-low, and 35-high. Among these encounters, 44.9% mapped to ETDRS level 20, 39.1% to 35-low, and 16.0% to 35-high (Table S9).

Table S9: Dataset 1 - Distribution of ETDRS severity levels among human-graded (usual DESP pathway) R1M0 encounters.

| **UKNSC Grade** | **ETDRS level** | | | |
| --- | --- | --- | --- | --- |
| | **20** | **35-low** | **35-high** | **Total (100%)** |
| **R1M0** | 17362 (44.9%) | 15103 (39.1%) | 6163 (16.0%) | 38628 |

We then examined the ETDRS mapping of R1M0 encounters that were classified as ARIAS test negative for each vendor. Table S10 summarises the number and percentage of R1M0 encounters mapped to each ETDRS level, stratified by ARIAS vendor. Across vendors, most R1M0 encounters that were ARIAS test negative mapped to ETDRS level 20, ranging from 56.9% to 66.9%. A smaller proportion mapped to ETDRS level 35-low, ranging from 23.9% to 35.1%. Only a small proportion of ARIAS test-negative R1M0 encounters mapped to ETDRS level 35-high, ranging from 4.8% to 9.2%, representing the more severe end of the R1M0 category.

Table S10: Dataset 1 - Distribution of ETDRS severity levels among ARIAS test-negative and R1M0 (usual DESP pathway) encounters, by vendor.

| **Vendor** | **ETDRS level** | | | |
| --- | --- | --- | --- | --- |
| | **20** | **35-low** | **35-high** | **Total (100%)** |
| DRISTi | 9040 (61.4%) | 4677 (31.8%) | 979 (6.7%) | 14696 |
| EyeArt | 3627 (61.5%) | 1995 (33.8%) | 284 (4.8%) | 5906 |
| Eyecheckup | 1657 (56.9%) | 1024 (35.1%) | 234 (8.0%) | 2915 |
| MONA | 13741 (66.1%) | 6027 (29.0%) | 1044 (5.0%) | 20812 |
| NEC | 802 (66.9%) | 287 (23.9%) | 110 (9.2%) | 1199 |
| OphtAI | 8078 (64.6%) | 3696 (29.6%) | 719 (5.8%) | 12493 |
| Remidio | 11326 (66.5%) | 4878 (28.6%) | 828 (4.9%) | 17032 |
| Retmarker | 11522 (57.1%) | 7049 (35.0%) | 1585 (7.9%) | 20156 |

### Impact of ARIAS test negatives and 24-month recall

Table S11: Dataset 1 - Referable diabetic retinopathy cases at baseline (usual DESP pathway without ARIAS) for encounters that were also ARIAS test negative: numbers referred, and treatment received.

| **Final human grade in the worse eye at baseline** | **Referable DR cases that were ARIAS test negative at baseline** | | | | | | | |
|---|---|---|---|---|---|---|---|---|
| | **DRISTi** | **EyeArt** | **Eyecheckup** | **MONA** | **NEC** | **OphtAI** | **Remidio** | **Retmarker** |
| **R1M1 n = 4,275** | 742 | 103 | 177 | 756 | 30 | 544 | 690 | 825 |
| n (%) referred urgent DR | 0 (0%) | 0 (0%) | 0 (0%) | 0 (0%) | 0 (0%) | 0 (0%) | 0 (0%) | 0 (0%) |
| n (%) referred to ophthalmology | 14 (0.33%) | 0 (0%) | 7(0.16%) | 19 (0.44%) | 0 (0%) | 12 (0.28%) | 9 (0.21%) | 10 (0.23%) |
| n treated within 1 year DR (non-DR) | 2 (2) | - | 1 (1) | 3 (3) | - | 2 (2) | 0 (3) | 3 (2) |
| n treated within >1 to 2 years DR (non-DR) | 1 (0) | - | 1 (0) | - | - | - | - | - |
| **R2M0/1 n = 1,187** | 19 | 2 | 3 | 16 | 2 | 18 | 13 | 25 |
| n (%) referred urgent DR | 0 (0%) | 0 (0%) | 0 (0%) | 0 (0%) | 0 (0%) | 0 (0%) | 0 (0%) | 0 (0%) |
| n (%) referred to ophthalmology | 2 (0.17%) | 0 (0%) | 2 (0.17%) | 1 (0.08%) | 0 (0%) | 2 (0.17%) | 1 (0.08%) | 3 (0.25%) |
| n treated within 1 year DR (non-DR) | - | - | - | - | - | - | 1 (0) | 1 (0) |
| n treated within >1 to 2 years DR (non-DR) | - | - | - | - | - | - | - | - |
| **R3M0/1 n = 892** | 6 | 4 | 20 | 19 | 3 | 26 | 16 | 8 |
| n (%) referred urgent DR | 5 (0.56%) | 4 (0.45%) | 15 (1.68%) | 16 (1.79%) | 3 (0.34%) | 19 (2.13%) | 14 (1.57%) | 8 (0.90%) |
| n (%) referred to ophthalmology | 0 (0%) | 0 (0%) | 1 (0.11%) | 1 (0.11%) | 0 (0%) | 4 (0.45%) | 1 (0.11%) | 0 (0%) |
| n treated within 1 year DR (non-DR) | - | - | 2 (4) | 2 (1) | - | 6 (1) | 2 (2) | 1 (0) |
| n treated within >1 to 2 years DR (non-DR) | - | - | - | - | - | - | - | - |
| **R3AM0/R3AM1 n = 706** | 5 | 4 | 15 | 16 | 3 | 19 | 14 | 8 |
| n (%) referred urgent DR | 5 (0.71%) | 4 (0.57%) | 15 (2.12%) | 16 (2.27%) | 3 (0.42%) | 19 (2.69%) | 14 (1.98%) | 8 (1.13%) |
| n (%) referred to ophthalmology | 0 (0%) | 0 (0%) | 0 (0%) | 0 (0%) | 0 (0%) | 0 (0%) | 0 (0%) | 0 (0%) |
| n treated within 1 year DR (non-DR) | - | - | 2 (4) | 2 (1) | - | 6 (1) | 2 (2) | 1 (0) |
| n treated within >1 to 2 years DR (non-DR) | - | - | - | - | - | - | - | - |
| **Total N= 6,354** | 767 | 109 | 200 | 791 | 35 | 588 | 719 | 858 |
| n (%) referred urgent DR | 5 (0.08%) | 4 (0.06%) | 15 (0.24%) | 16 (0.25%) | 3 (0.05%) | 19 (0.30%) | 14 (0.22%) | 8 (0.13%) |
| n (%) referred to ophthalmology | 16 (0.25%) | 0 (0%) | 10 (0.16%) | 21 (0.33%) | 0 (0%) | 18 (0.28%) | 11 (0.17%) | 13 (0.20%) |
| n treated within 1 year DR (non-DR) | 2 (2) | - | 3 (5) | 5 (4) | - | 8 (3) | 3 (5) | 5 (2) |
| n treated within >1 to 2 years DR (non-DR) | 1 (0) | - | 1 (0) | - | - | - | - | - |

Most ARIAS test-negative cases occurred in lower-severity DR categories, particularly R1M1. Patients who had referable DR at baseline, tested negative by ARIAS, and were referred immediately to ophthalmology are summarised in Supplementary Table S10. Among those referred immediately, urgent referrals were predominantly observed in more severe DR stages, mainly within the R3 groups. Among ARIAS test-negative cases, between 3 to 19 patients out of referable cases at baseline were referred for urgent DR evaluation and between 0 to 21 patients ophthalmology consultation across all ARIAS systems. Among these referred cases, the highest number of patients receiving treatment within 1 year for DR was 8 for vendor F. Only one patient each in the vendor A and vendor C received treatment within >1 to 2 years for DR, while no patients from the other systems received treatment during this period indicating that most referred patients received treatment within the first year.

Supplementary Table S11 summarises patients who had referable DR at baseline, tested negative by ARIAS, and were not referred immediately to ophthalmology (delayed referrals within 24 months of baseline). Among these delayed referrals, majority were not urgent DR referrals. Nearly all delayed referrals had R1M1 at baseline, with only a few R2M0/R2M1 and stable R3 cases (R3SM0); no active R3 cases were delayed. Among these patients, only one patient missed by vendor C received DR treatment within one year, and one patient missed by vendor D received DR treatment between one and two years after baseline. All other delayed treatment opportunities missed by ARIAS were for non-DR conditions.

Supplementary Table S12 presents patients with non-referable DR at baseline who tested negative by ARIAS, progressed to referable DR within 24 months of baseline, and were subsequently referred to ophthalmology. Across all vendors, all patients who progressed to R3 were referred urgently for DR. However, only a small proportion of referred patients received treatment, and among those treated, the majority received treatment for non-DR conditions between one and two years after baseline.

Table S12: Dataset 1 - Referable diabetic retinopathy cases at baseline (usual DESP pathway without ARIAS) for encounters that were also ARIAS test negative: number of referrals at a future encounter after baseline, and treatment received.

| **Final human grade in the worse eye at baseline** | **Referable DR cases that were ARIAS test negative at baseline** | | | | | | | |
| --- | --- | --- | --- | --- | --- | --- | --- | --- |
| | **DRISTi** | **EyeArt** | **Eyecheckup** | **MONA** | **NEC** | **OphtAI** | **Remidio** | Retmarker |
| **R1M1 n = 4,275** | 742 | 103 | 177 | 756 | 30 | 544 | 690 | 825 |
| n (%) referred urgent DR within 24 months | 3 (0.07%) | 0 (0%) | 0 (0%) | 1 (0.02%) | 0 (0%) | 2 (0.05%) | 1 (0.02%) | 1 (0.02%) |
| n (%) referred to ophthalmology within 24 months | 47 (1.10%) | 10 (0.23%) | 18 (0.42%) | 66 (1.54%) | 4 (0.09%) | 54 (1.26%) | 58 (1.36%) | 56 (1.31%) |
| n treated within 1 year DR (non-DR) | 0 (1) | - | 1 (0) | 0 (2) | - | 1 (1) | 0 (1) | 0 (2) |
| n treated within >1 to 2 years DR (non-DR) | 0 (5) | - | 0 (0) | 0 (6) | - | 0 (4) | 0 (4) | 0 (2) |
| **R2M0/1 n = 1,187** | 19 | 2 | 3 | 16 | 2 | 18 | 13 | 25 |
| n (%) referred urgent DR within 24 months | 0 (0%) | 0 (0%) | 0 (0%) | 0 (0%) | 0 (0%) | 0 (0%) | 0 (0%) | 0 (0%) |
| n (%) referred to ophthalmology within 24 months | 1 (0.08%) | 0 (0%) | 0 (0%) | 0 (0%) | 0 (0%) | 1 (0.08%) | 1 (0.08%) | 2 (0.17%) |
| n treated within 1 year DR (non-DR) | - | - | - | - | - | - | - | - |
| n treated within >1 to 2 years DR (non-DR) | - | - | - | - | - | - | - | - |
| **R3M0/1 n = 892** | 6 | 4 | 20 | 19 | 3 | 26 | 16 | 8 |
| n (%) referred urgent DR within 24 months | 0 (0%) | 0 (0%) | 0 (0%) | 0 (0%) | 0 (0%) | 0 (0%) | 0 (0%) | 0 (0%) |
| n (%) referred to ophthalmology within 24 months | 1 (0.11%) | 0 (0%) | 1 (0.11%) | 0 (0%) | 0 (0%) | 0 (0%) | 0 (0%) | 0 (0%) |
| n treated within 1 year DR (non-DR) | 0 (1) | - | - | - | - | - | - | - |
| n treated within >1 to 2 years DR (non-DR) | - | - | 0 (1) | - | - | - | - | - |
| *Only 2 R3SM0 cases | | | | | | | | |
| **Total N= 6,354** | 767 | 109 | 200 | 791 | 35 | 588 | 719 | 858 |
| n (%) referred urgent DR within 24 months | 3 (0.05%) | 0 (0%) | 0 (0%) | 1 (0.02%) | 0 (0%) | 2 (0.03%) | 1 (0.02%) | 1 (0.02%) |
| n (%) referred to ophthalmology within 24 months | 49 (0.77%) | 10 (0.16%) | 19 (0.30%) | 66 (1.04%) | 4 (0.06%) | 55 (0.87%) | 59 (0.93%) | 58 (0.91%) |
| n treated within 1 year DR (non-DR) | 0 (2) | - | 1 (0) | 0 (2) | - | 1 (1) | 0 (1) | 0 (2) |
| n treated within >1 to 2 years DR (non-DR) | 0 (5) | - | 0 (1) | 0 (6) | - | 0 (3) | 0 (4) | 0 (2) |

Table S13: Dataset 1 - Incident referable diabetic retinopathy among those that were ARIAS test negative and final human grade was no referable DR at baseline (usual DESP pathway without ARIAS). Cases were referred at a future encounter after baseline.

| **Final human grade in the worse eye for incident referable DR cases occurring up to 24 months after baseline** | **Incident referable DR within 24 months of baseline among those with ARIAS test negative results at baseline** | | | | | | | |
|---|---|---|---|---|---|---|---|---|
| | **DRISTi** | **EyeArt** | **Eyecheckup** | **MONA** | **NEC** | **OphtAI** | **Remidio** | **Retmarker** |
| **R1M1 n =2,415** | 888 | 413 | 281 | 1,122 | 176 | 827 | 952 | 1,097 |
| n (%) referred urgent DR | 6 (0.25%) | 3 (0.12%) | 2 (0.08%) | 6 (0.25%) | 0 (0%) | 3 (0.12%) | 6 (0.25%) | 5 (0.21%) |
| n (%) referred to ophthalmology | 5 (0.21%) | 3 (0.12%) | 5 (0.21%) | 11 (0.46%) | 4 (0.17%) | 10 (0.41%) | 11 (0.46%) | 14 (0.58%) |
| n treated within 1 year DR (non-DR) | 0 (1) | 0 (1) | - | 0 (2) | - | 0 (1) | 0 (2) | 0 (2) |
| n treated within >1 to 2 years DR (non-DR) | - | - | 0 (3) | 0 (3) | 0 (1) | 0 (3) | 0 (3) | 0 (3) |
| **R2M0/1 n = 401** | 55 | 11 | 6 | 37 | 2 | 40 | 39 | 72 |
| n (%) referred urgent DR | 1 (0.25%) | 0 (0%) | 0 (0%) | 1 (0.25%) | 0 (0%) | 1 (0.25%) | 0 (0%) | 0 (0%) |
| n (%) referred to ophthalmology | 6 (1.50%) | 2 (0.50%) | 1 (0.25%) | 10 (2.49%) | 0 (0%) | 10 (2.49%) | 6 (1.50%) | 12 (2.99%) |
| n treated within 1 year DR (non-DR) | 0 (1) | - | - | - | - | 0 (1) | - | - |
| n treated within >1 to 2 years DR (non-DR) | 0 (1) | - | - | 1 (2) | - | 1 (1) | 1 (1) | 2 (1) |
| **R3AM0/R3AM1 n = 64** | 13 | 8 | 7 | 20 | 4 | 14 | 16 | 19 |
| n (%) referred urgent DR | 13 (20.31%) | 8 (12.50%) | 7 (10.94%) | 20 (31.25%) | 4 (6.25%) | 14 (21.88%) | 16 (25.00%) | 19 (29.69%) |
| n (%) referred to ophthalmology | 0 (0%) | 0 (0%) | 0 (0%) | 0 (0%) | 0 (0%) | 0 (0%) | 0 (0%) | 0 (0%) |
| n treated within 1 year DR (non-DR) | 0 (2) | 0 (2) | 0 (1) | 1 (4) | 0 (1) | 0 (3) | 0 (4) | 0 (4) |
| n treated within >1 to 2 years DR (non-DR) | 1 (7) | 0 (6) | 0 (6) | 0 (10) | 0 (3) | 0 (9) | 0 (10) | 0 (10) |
| **Total N= 2,880** | 956 | 432 | 294 | 1,179 | 182 | 881 | 1,007 | 1,188 |
| n (%) referred urgent DR | 20 (0.69%) | 11 (0.38%) | 9 (0.31%) | 27 (0.94%) | 4 (0.14%) | 18 (0.62%) | 22 (0.76%) | 24 (0.83%) |
| n (%) referred to ophthalmology | 11 (0.38%) | 5 (0.17%) | 6 (0.21%) | 21 (0.73%) | 4 (0.14%) | 20 (0.69%) | 17 (0.59%) | 26 (0.90%) |
| n treated within 1 year DR (non-DR) | 0 (4) | 0 (3) | 0 (1) | 1 (6) | 0 (1) | 0 (5) | 0 (6) | 0 (6) |
| n treated within >1 to 2 years DR (non-DR) | 1 (8) | 0 (6) | 0 (9) | 1 (15) | 0 (4) | 1 (13) | 1 (14) | 2 (14) |
